# Video-based digital measures are more sensitive than clinical ratings for monitoring progression of the bradykinesia complex in early Parkinson’s disease

**DOI:** 10.64898/2026.12.21.26371109

**Authors:** Tahereh Zarrat Ehsan, Michael Tangermann, SooYoon Shin, Bastiaan R. Bloem, Luc J. W. Evers

## Abstract

**Background:** Despite advances in video-based quantification of motor tasks in Parkinson’s disease (PD), their ability to capture longitudinal disease progression remains largely unknown. We evaluated whether interpretable computer vision measures for the bradykinesia complex capture disease progression and dopaminergic medication effects more sensitively than clinical ratings.

**Methods:** We analyzed 5,999 video recordings from 419 unique individuals with early-stage Parkinson’s disease participating in the Personalized Parkinson Project (415 for finger tapping and 414 for leg agility), with assessments conducted annually across three visits in both OFF- and ON-medication states. We extracted previously developed interpretable video-based measures from the MDS-UPDRS Part III finger-tapping and leg-agility tasks to quantify hypokinesia, bradykinesia, sequence effects, and hesitation–halts. Bayesian linear mixed-effects models were used to quantify the sensitivity of these measures to disease progression over visits and dopaminergic medication effects within a visit and to compare their sensitivity with that of clinical ratings.

**Findings:** Several individual video-based measures showed greater sensitivity to disease progression than clinical ratings. For finger tapping, three video-based measures in the OFF state and one in the ON state showed significantly greater annual worsening (OFF range: 0.12–0.23 SD units/year, ON: 0.25 SD units/year) than the corresponding MDS-UPDRS ratings (OFF: 0.06 SD units/year, ON: 0.14 SD units/year). For leg agility, six video-based measures in the OFF state and eight in the ON state showed significantly greater annual worsening (OFF range: 0.18–0.32 SD units/year, ON range: 0.10–0.21 SD units/year) than the MDS-UPDRS (OFF: 0.05 SD units/year, ON: 0.00 SD units/year). In contrast, video-based measures did not show greater sensitivity to dopaminergic medication. For finger tapping, clinical ratings showed significantly larger ON-OFF improvement (0.34 SD units) than the digital measures (range: 0.11–0.21 SD units). For leg agility, one video-based measure showed a larger ON-OFF improvement (0.30 SD units) than the clinical rating (0.21 SD units), although the evidence for a difference was insufficient. The response profiles of the measures differed between disease progression and medication effects. Hesitation-halt measures showed consistent worsening over time while demonstrating comparatively little responsiveness to medication. Bradykinesia improved after medication intake and, unexpectedly, also improved longitudinally. These improvements were associated with worsening hypokinesia, indicating a shift toward faster but smaller movements from the initial baseline to follow-up assessments. Sequence-effect measures showed no evidence of change in response to either disease progression or medication.

**Interpretation:** Computer vision-based quantification of motor tasks, particularly of hesitations-halts, offers increased sensitivity to disease progression. Accounting for strategy shifts and familiarization during data collection could further improve reliability. Video-derived motor assessment offers a scalable approach for future home-based monitoring and for providing more sensitive outcome measures in disease-modifying trials.

## Introduction

Parkinson’s disease (PD) is one of the most common and fastest growing neurodegenerative disorders worldwide [1]. PD not only impacts daily functioning and quality of life of those affected, but also places a significant emotional, physical, and financial burden on their families and the broader healthcare system [2]. The disease manifests heterogeneously across individuals, with substantial variability in symptoms, disease progression, and responsiveness to treatment [3]. To address this variability, it is essential to develop objective monitoring systems capable of capturing individual disease progression and response to medication. Such systems could enable more precise and personalized treatment planning, and also provide more sensitive outcome measures to evaluate new therapies, particularly those aiming to achieve disease modification.

PD is characterized by a broad range of motor symptoms, including bradykinesia (slowness of movement), hypokinesia (reduced movement amplitude), sequence effect (progressive reduction in movement speed and amplitude during repetitive tasks), and hesitation–halts (interruptions and irregularities in movement execution), together this is described as the “bradykinesia complex” [4]. These symptoms are typically assessed using the Movement Disorder Society–sponsored revision of the Unified Parkinson’s Disease Rating Scale (MDS–UPDRS) Part III. During tasks such as finger tapping and leg agility, a single 5-point ordinal score (ranging from 0=normal to 4=severely impaired) is assigned that reflects the overall severity of motor impairment. However, this score is prone to considerable inter- and intra-rater variability [5]. Also, the current scale does not distinguish between the different components of the overall bradykinesia complex. This may explain why this current clinical assessment provides limited granularity and sensitivity for detecting longitudinal disease progression.

Recent advances in computer vision have enabled objective quantification of bradykinesia from videos of standardized motor tasks [6]. Most studies have been cross-sectional, although one recent longitudinal study found that video-derived finger-tapping measures detected changes in movement speed and timing that were not captured by the corresponding clinical score [7]. However, this study involved only a small cohort, focused exclusively on finger tapping, and assessed participants solely in the OFF-medication state. It consequently remains unclear whether video-derived measures provide greater sensitivity to disease progression than clinical ratings, whether this sensitivity generalizes to lower-limb tasks, and how progression-related changes compare with short-term dopaminergic medication effects.

Here, we address these open questions using data from the Personalized Parkinson Project, comprising 5,999 videos from 419 unique individuals with early-stage PD (415 for finger tapping and 414 for leg agility), assessed annually over three visits in both OFF- and ON-medication states. We applied previously developed interpretable computer-vision measures to finger-tapping and leg-agility recordings to quantify distinct components of the “bradykinesia complex”, including hypokinesia, bradykinesia, sequence effects, and hesitation–halts [8, 9]. We then directly compared the sensitivity of these measures to disease progression and dopaminergic medication effects with the sensitivity of the corresponding MDS–UPDRS ratings.

## Methods

### Study design and population

The Personalized Parkinson Project [10] is a prospective, longitudinal, single-center cohort study that enrolled 517 individuals with early-stage PD. Inclusion criteria were age *>*18 years and PD diagnosis within the past five years. Only participants receiving dopaminergic therapy at all three visits (baseline, year 1, and year 2) were eligible for inclusion, to enable assessment of ON–OFF medication differences. Participants who initiated dopaminergic therapy during follow-up were therefore excluded. Following participant and video eligibility criteria, the final analytical dataset comprised 415 participants for finger tapping and 414 for leg agility, representing 419 unique individuals across the two tasks. Participants were followed for two years with three annual in-clinic assessments, including the MDS-UPDRS Part III. At each visit, assessments were performed in both the OFF- and ON-medication states while participants were video-recorded. For the OFF-state assessment, participants had refrained from dopaminergic medication for at least 12 hours (mean of 15.22 *±* 2.32 hours). After intake of their regular morning medication, assessments were repeated once participants had reached a clinically defined ON state (approximately one hour after medication intake). An overview of the longitudinal study design and analysis workflow is presented in Figure 1.

**Figure 1:**
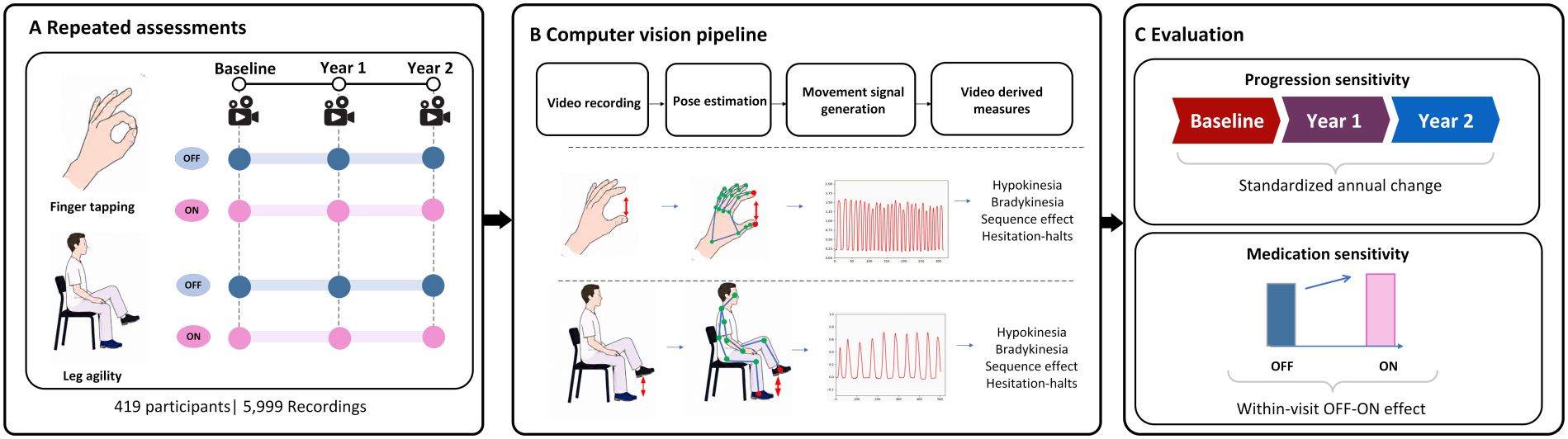
Overview of the study design and analysis workflow. Participants underwent repeated video-recorded motor assessments at baseline, Year 1, and Year 2 in both OFF- and ON-medication states. Finger-tapping and leg-agility recordings were processed using previously developed computer-vision pipelines to derive interpretable video-based measures quantifying distinct components of the “bradykinesia complex”, including hypokinesia, bradykinesia, sequence effects, and hesitation–halts. Linear mixed-effects models were used to evaluate the sensitivity of these measures to disease progression and short-term dopaminergic medication effects.

The Personalized Parkinson Project was conducted in accordance with the Declaration of Helsinki and Good Clinical Practice guidelines, and was approved by the local medical ethics committee (Commissie Mensgebonden Onderzoek, regio Arnhem-Nijmegen, reference number 2016–2934). All participants provided informed consent prior to enrollment.

### Video recordings and clinical ratings

We used video recordings of the finger-tapping and leg-agility tasks from Part III of the MDS-UPDRS. Most videos were recorded from a frontal view, although some were captured from an oblique angle. The distance between the participant and the camera ranged from 1 to 2.5 m. This variability reflects the real-world recording conditions of the dataset. Videos were recorded in high-definition (HD) format. Most recordings were captured at 25 frames per second (FPS), while a small subset was recorded at 50 FPS. Videos were included when the recording quality was sufficient for reliable keypoint extraction. Recordings were excluded due to substantial occlusion, movement outside the camera field of view, insufficient hand visibility for reliable keypoint detection (primarily when participants were positioned too far from the camera), poor lighting, repeated task instructions, or a recording duration shorter than 10 s. An overview of the participant and video selection process, including the number of recordings excluded for each criterion, is shown in Figure 2. As video quality and availability varied across visits, participants did not necessarily contribute eligible recordings at every assessment. Consequently, the number of participants included at each visit varied.

**Figure 2:**
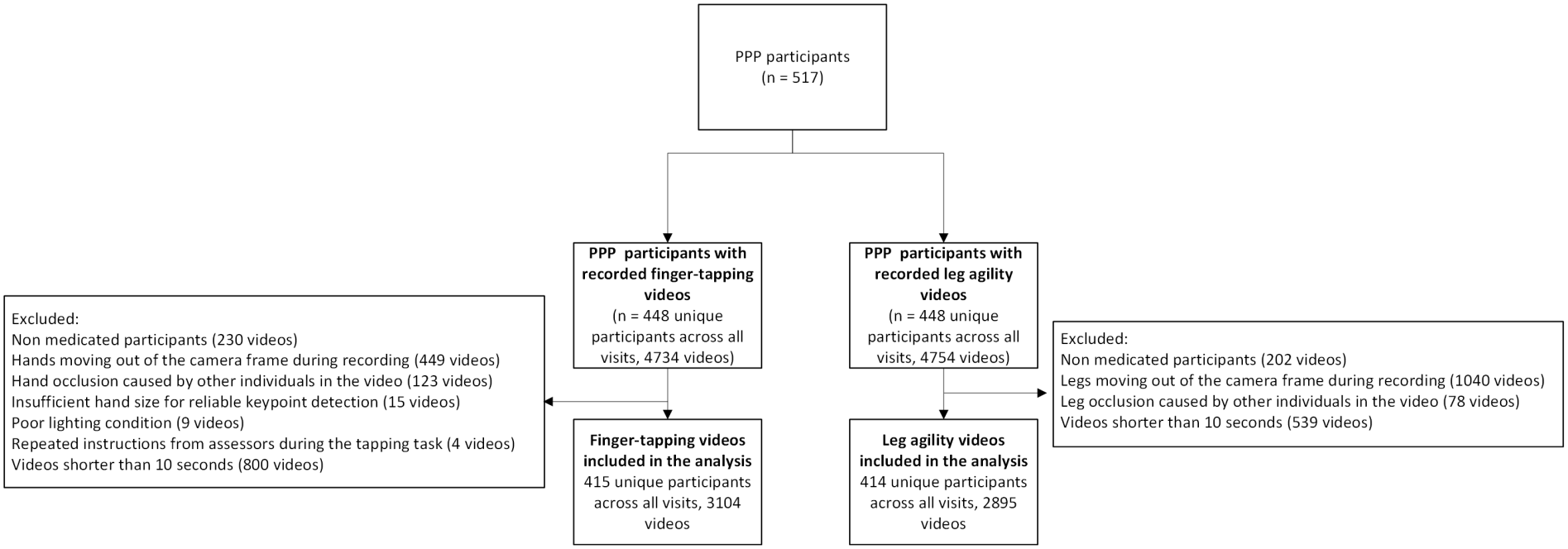
Participant and video inclusion flowchart. The diagram summarizes the inclusion and exclusion process starting from all Personalized Parkinson Project (PPP) participants, separately for finger-tapping and leg-agility tasks. Videos were excluded based on predefined quality criteria, including occlusions, body parts moving out of frame, insufficient recording duration, and missing medication information. Participant counts represent unique individuals across all three visits. Participant counts at each visit are provided in Table 1.

For the clinical ratings, we used the MDS-UPDRS part III ratings performed by trained and certified assessors following standardized protocols. For the finger-tapping videos, most recordings (88.5 %) had a single clinical rating, while a subset (11.5 %) received additional independent ratings from different assessors based on the video recordings. Similarly, for the leg-agility videos, most recordings (85.6 %) had a single clinical rating, while a subset (14.4 %) received multiple independent ratings. For videos with multiple ratings, the final score was determined using majority voting. The most and least affected sides were determined at baseline based on the lateralized bradykinesia items of the MDS-UPDRS Part III (finger tapping, hand movements, pronation–supination, toe tapping, and leg agility). The side with the higher aggregate score across these items was classified as the most affected side, and this classification was retained for all subsequent visits.

### Computer vision pipeline

The computer vision pipeline used to derive interpretable video-based measures is illustrated in Figure 1B. To facilitate reproducibility and application in future studies, the pipeline has been made publicly available as an open-source repository (tappyPD). Detailed descriptions of the quantification procedures and their validation are provided in our previous works [9, 8]. In brief, videos of the MDS–UPDRS finger-tapping and leg-agility tasks were analyzed with pose estimation algorithms to extract hand and leg movement signals, from which twelve motor characteristics were derived per motor task across four clinically defined domains: hypokinesia, bradykinesia, sequence effect, and hesitation–halts.

*Hypokinesia* was quantified as the average movement amplitude (the average finger-opening amplitude for finger tapping and average leg-raising amplitude for leg agility).

*Bradykinesia* was characterized by the average cycle duration, representing the average time required to complete a full index–thumb tap (finger tapping) or a leg raise–stomp cycle (leg agility).

*Sequence effect* captured the progressive decrement of movement performance within a single task execution, estimated using linear regression. Three measures were derived: amplitude slope (progressive reduction in movement amplitude), speed slope (progressive reduction in movement speed), and cycle duration slope (progressive increase in cycle duration).

*Hesitation–halts* quantified movement irregularities and interruptions. Five measurements were extracted: the coefficients of variation (CV) of amplitude and of cycle duration (irregularity in amplitude and timing), the CVs of cycle-average speed (CAS) and cycle-maximum speed (CMS) (speed inconsistency), and the number of interruptions (cycle duration of longer than two times the median of all cycle durations) detected within a sequence.

*Combined hypo- & bradykinesia* was quantified using average CAS and CMS, which integrate movement amplitude and timing.

## Evaluation

### Longitudinal and medication effect modeling

In total, twelve video-derived measures were obtained both for finger tapping and for leg agility, based on our previous work [9, 8]. To evaluate the sensitivity of each measure to (1) disease progression over visits, and (2) dopaminergic medication effects within a visit, we used linear mixed-effects (LME) models. For each measure, a single model was fitted including time (years since baseline visit), medication state (ON vs. OFF), side (most affected side (MAS) vs. least affected side (LAS)), and their two-way interactions as fixed effects. Participant-specific random intercepts and random slopes for time were included to account for within-participant correlations in repeated measurements. For participant *i* at visit *j*, let *Y*_*ijsm*_ denote the *z*-scored outcome measured on side *s ∈ {*LAS, MAS*}* and medication state *m ∈ {*OFF, ON*}*. The model specification is:

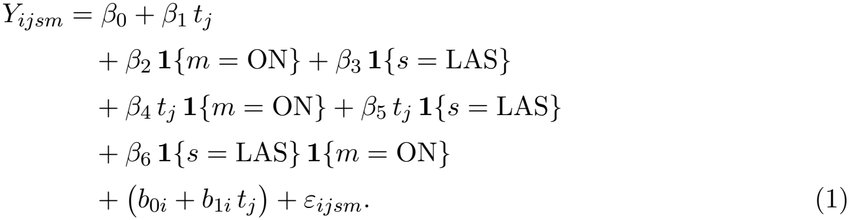

Here, *t*_*j*_ denotes time in years since the baseline visit. Indicator functions **1**{·} take the value 1 when the condition is true and 0 otherwise. Therefore, the reference condition corresponds to the most affected side in the OFF-medication state. Accordingly, *β*_1_ represents the annual rate of change for this reference condition, quantifying disease progression, while *β*_2_ captures the medication effect (ON – OFF) for the MAS. Interaction terms *β*_4_ and *β*_5_ capture differences in annual rate of change between medication states and sides, respectively, and *β*_6_ captures differences in medication effects(ON–OFF) between sides. The terms *b*_0*i*_ and *b*_1*i*_ represent participant-specific random intercepts and random slopes for time, respectively, while *ε*_*ijsm*_ denotes the residual error.

To directly compare digital measures with clinical ratings, we fitted a bivariate LME model for each measure, jointly modeling the video-derived measure and its corresponding MDS-UPDRS score as a two-dimensional outcome. Both measures were *z*-scored and modeled using the same fixed-effects structure with outcome-specific coefficients, enabling a direct comparison of standardized effect sizes. Random intercepts and slopes were specified separately for each outcome and allowed to be correlated, with random effects assumed to follow a multivariate normal distribution with an unstructured covariance matrix. Residual errors were also modeled jointly, allowing for outcome-specific residual variances and residual correlation between the two outcomes. Bayesian models were fitted using the brms package (version 2.23.0) [11] in R, with four Markov chain Monte Carlo (MCMC) chains of 2,000 iterations each, including 1,000 warm-up iterations, yielding 4,000 post-warm-up posterior draws. Default brms priors were used. Comparisons between digital and clinical measures were performed using posterior contrasts of their fixed effects within the joint model. Posterior probabilities were computed to quantify the evidence that a digital measure exhibited a larger effect size than the corresponding MDS-UPDRS score. A posterior probability greater than 0.95 was considered evidence of a larger effect, with thresholds of 0.99 and 0.999 indicating increasingly stronger evidence.

### Robustness analyses

We performed two additional analyses to assess the robustness of our findings. First, to examine the potential influence of excluding videos with a shorter duration than 10 seconds, we repeated the analyses of disease progression and dopaminergic medication effects after reducing the minimum eligible recording duration from 10 to 8 seconds.

Second, in addition to the LME model, we also estimated the standardized response mean (SRM) of within-participant longitudinal and ON–OFF changes, separately for the most and least affected sides. SRM was defined as the mean within-participant change divided by the standard deviation of individual changes.

## Results

The clinical and demographic characteristics of the included participants—age, sex, disease duration, MDS–UPDRS subscores, Hoehn & Yahr stage, and levodopa equivalent daily dose (LEDD) at baseline, 1-year, and 2-year follow-up—are summarized in Table 1.

**Table 1:** Demographics and clinical characteristics of Personalized Parkinson Project video dataset at baseline, 1-year, and 2-year follow-up.

|  | **Baseline** |  | **1-year follow-up** |  | **2-year follow-up** |  |
|  | finger tapping | leg agility | finger tapping | leg agility | finger tapping | leg agility |
|---|---|---|---|---|---|---|
| Number of participants with eligible recordings | 357 | 314 | 339 | 331 | 372 | 323 |
| Number of videos (ON/OFF) | 462 / 553 | 427 / 463 | 483 / 526 | 503 / 511 | 526 / 554 | 506 / 485 |
| Age (years) | 61.92 ± 8.38 | 61.73 ± 8.48 | - | - | - | - |
| Sex (Male/Female) | 207 / 150 | 191 / 123 | - | - | - | - |
| Disease duration since diagnosis (months) | 30.98 ± 17.16 | 31.24 ± 17.33 | - | - | - | - |
| MDS-UPDRS II | 2.89 ± 2.44 | 2.69 ± 2.33 | 2.85 ± 2.75 | 2.88 ± 2.71 | 3.07 ± 2.77 | 2.95 ± 2.73 |
| MDS-UPDRS III (OFF) | 33.17 ± 12.11 | 33.55 ± 12.00 | 35.33 ± 11.96 | 35.37 ± 11.85 | 37.72 ± 13.17 | 37.49 ± 13.04 |
| MDS-UPDRS III (ON) | 28.00 ± 11.40 | 28.79 ± 11.19 | 29.98 ± 11.44 | 30.11 ± 11.00 | 31.30 ± 12.55 | 31.98 ± 12.58 |
| MDS-UPDRS IV | 2.86 ± 3.11 | 2.72 ± 3.10 | 3.06 ± 3.18 | 3.11 ± 3.21 | 3.67 ± 3.21 | 3.73 ± 3.31 |
| Hoehn & Yahr (OFF) |  |  |  |  |  |  |
| Stage 0 | 0 (0.0 %) | 0 (0.0 %) | 0 (0.0 %) | 0 (0.0 %) | 0 (0.0 %) | 0 (0.0 %) |
| Stage 1 | 21 (6.4 %) | 17 (6.2 %) | 5 (1.6 %) | 5 (1.7 %) | 1 (0.3 %) | 1 (0.4 %) |
| Stage 2 | 271 (82.4 %) | 227 (82.8 %) | 271 (87.7 %) | 253 (87.5 %) | 295 (88.1 %) | 246 (88.5 %) |
| Stage 3 | 36 (10.9 %) | 29 (10.6 %) | 30 (9.7 %) | 27 (9.3 %) | 35 (10.4 %) | 28 (10.1 %) |
| Stage 4 | 1 (0.3 %) | 1 (0.4 %) | 3 (1.0 %) | 4 (1.4 %) | 3 (0.9 %) | 2 (0.7 %) |
| Stage 5 | 0 (0.0 %) | 0 (0.0 %) | 0 (0.0 %) | 0 (0.0 %) | 1 (0.3 %) | 1 (0.4 %) |
| Hoehn & Yahr (ON) |  |  |  |  |  |  |
| Stage 0 | 0 (0.0 %) | 2 (0.8 %) | 0 (0.0 %) | 0 (0.0 %) | 0 (0.0 %) | 0 (0.0 %) |
| Stage 1 | 18 (6.5 %) | 21 (8.2 %) | 3 (1.0 %) | 4 (1.3 %) | 1 (0.3 %) | 3 (1.0 %) |
| Stage 2 | 248 (89.2 %) | 226 (87.9 %) | 278 (94.2 %) | 282 (93.4 %) | 304 (95.0 %) | 280 (95.9 %) |
| Stage 3 | 11 (4.0 %) | 7 (2.7 %) | 10 (3.4 %) | 12 (4.0 %) | 11 (3.4 %) | 5 (1.7 %) |
| Stage 4 | 1 (0.4 %) | 1 (0.4 %) | 4 (1.4 %) | 4 (1.3 %) | 2 (0.6 %) | 2 (0.7 %) |
| Stage 5 | 0 (0.0 %) | 0 (0.0 %) | 0 (0.0 %) | 0 (0.0 %) | 2 (0.6 %) | 2 (0.7 %) |
| LEDD (mg/day) | 542.69 ± 319.67 | 542.40 ± 326.73 | 673.89 ± 388.19 | 679.41 ± 394.03 | 776.14 ± 413.06 | 778.80 ± 423.79 |

*Note:* Data are presented as mean ± standard deviation (SD) for continuous variables and n (%) for categorical variables. ON and OFF refer to medication states; LEDD = levodopa equivalent daily dose; MDS-UPDRS = Movement Disorder Society–Unified Parkinson's Disease Rating Scale.

### Sensitivity to disease progression

The left panels of figures 3 and 4 show the standardized annual changes in the clinical scores and video-derived measures for finger tapping and leg agility, respectively, for the most affected side.

**Figure 3:**
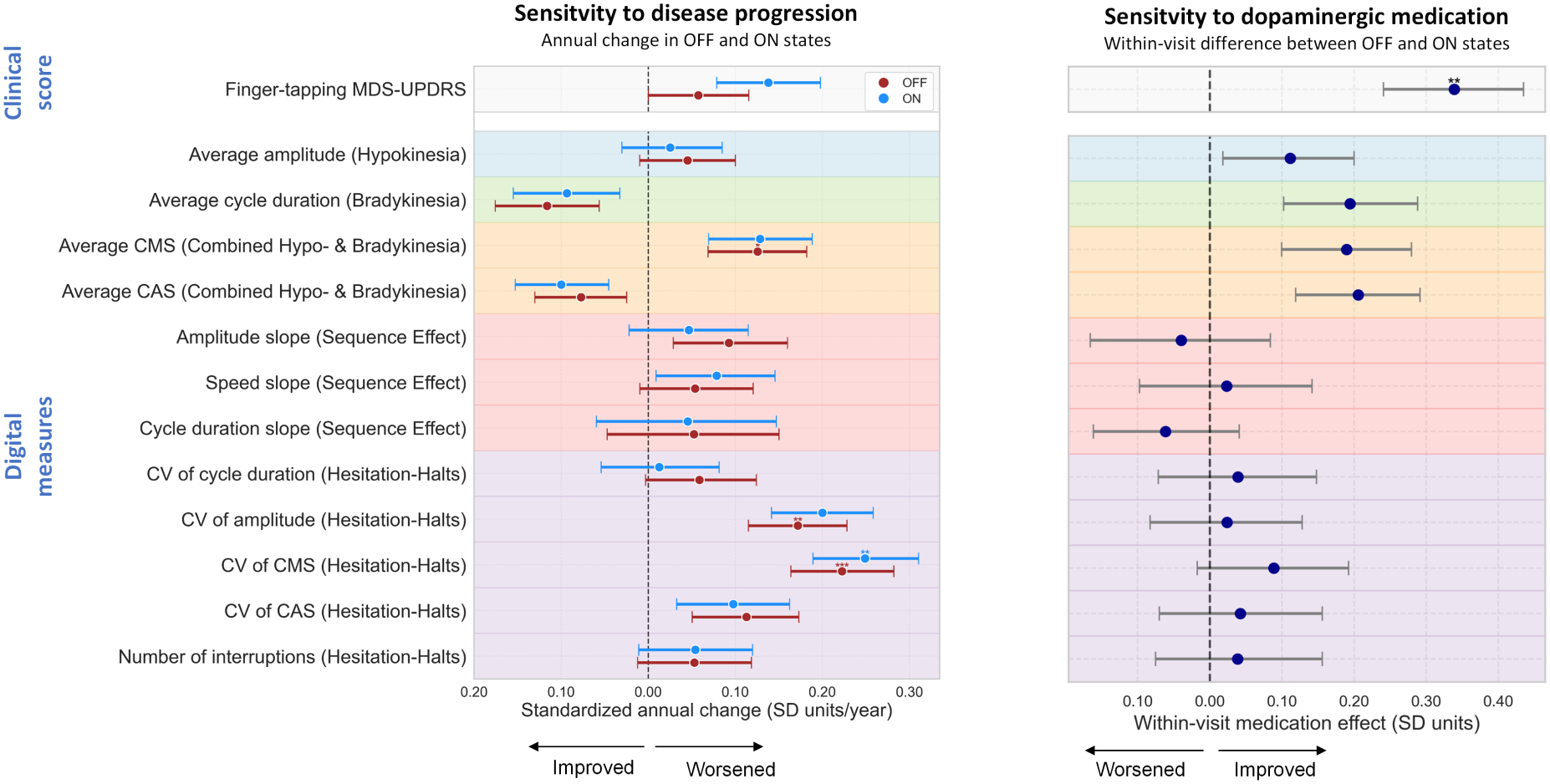
Finger tapping: sensitivity to disease progression and dopaminergic medication. The left panel shows the progression slope for the OFF-medication state (*β*_1_) and the ON-medication state (*β*_1_ + *β*_4_), where *β*_4_ represents the interaction between time and medication state. The right panel shows sensitivity to dopaminergic medication (*β*_2_), representing the within-visit difference between ON- and OFF-medication states (ON–OFF) at baseline. Red and blue asterisks (*, **, ***) indicate Bayesian evidence that video-derived measures exhibit larger standardized progression effects than the corresponding MDS-UPDRS rating in the OFF- and ON-medication states, respectively. The black asterisk indicates evidence that the MDS-UPDRS rating exhibits a larger standardized medication effect than the video-derived average cycle duration. Asterisks are based on one-sided posterior probabilities (\**>* 0.95, \*\**>* 0.99, \*\*\**>* 0.999). For ease of interpretation, effect directions were aligned such that positive medication effects represented improvement and positive longitudinal effects represented worsening.

**Figure 4:**
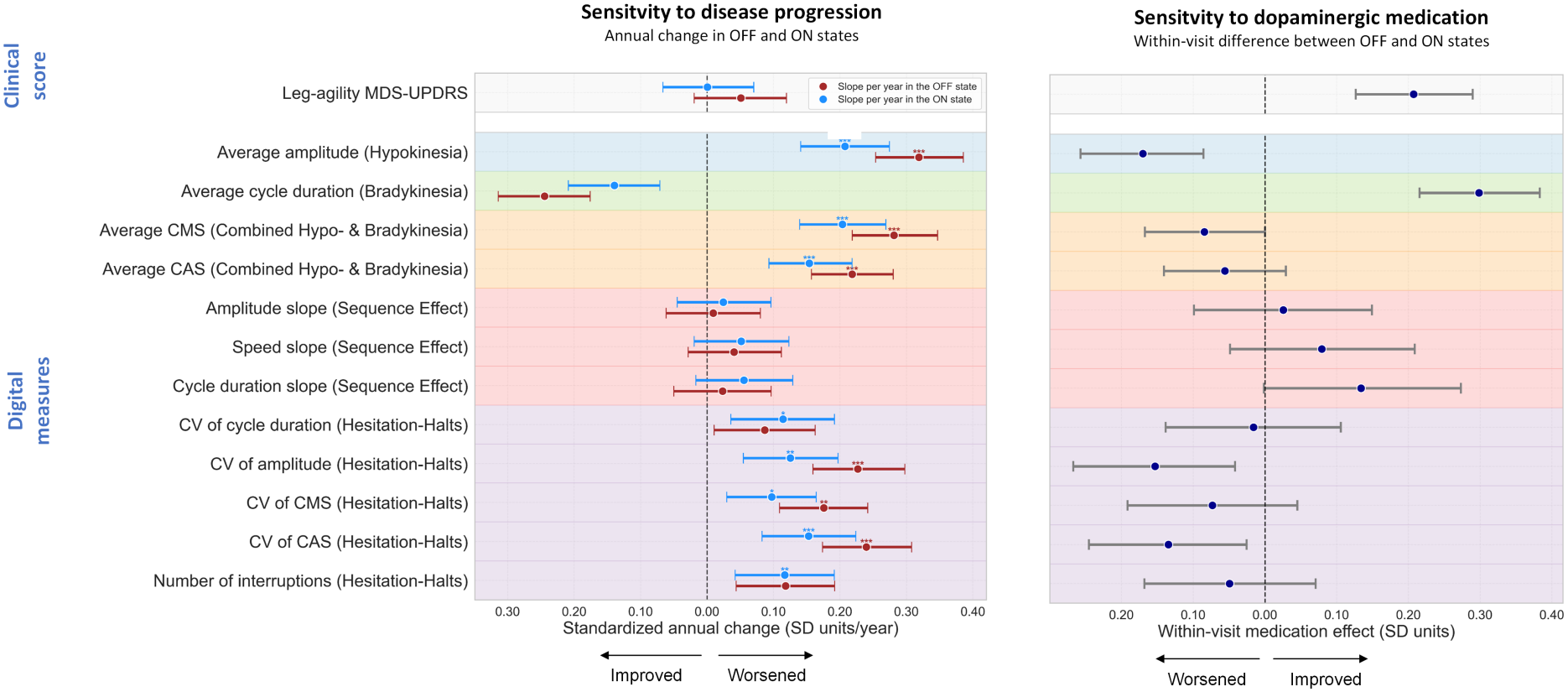
Leg agility: sensitivity to disease progression and dopaminergic medication. The left panel shows the progression slope for the OFF-medication state (*β*_1_) and the ON-medication state (*β*_1_ + *β*_4_), where *β*_4_ represents the interaction between disease progression and medication state. The right panel shows sensitivity to dopaminergic medication (*β*_2_), representing the within-visit difference between ON- and OFF-medication states (ON-–OFF) at baseline. Red and blue asterisks (*, **, ***) indicate Bayesian evidence that video-derived measures exhibit larger standardized progression effects than the corresponding MDS-UPDRS rating in the OFF- and ON-medication states, respectively. Asterisks are based on one-sided posterior probabilities (\**>* 0.95, \*\**>* 0.99, \*\*\**>* 0.999). For ease of interpretation, effect directions were aligned such that positive medication effects represented improvement and positive longitudinal effects represented worsening.

For finger tapping, the clinical MDS-UPDRS score showed relatively small annual changes in the OFF state (0.06 SD units/year, 95 % credible interval (CI) 0.00–0.12) and the ON state (0.14 SD units/year, 95 % CI 0.08–0.20). Out of the twelve video-derived measures, multiple showed a larger sensitivity to disease progression: Hypokinesia and hesitation–halt measures generally worsened over time. Here, the movement amplitude decreased, while the variability of amplitude, CMS, and CAS increased, indicating progressively smaller and more irregular movements. The most sensitive video-derived measure was the CV of CMS (0.23 SD units/year, 95 % CI 0.17–0.28 in the OFF state, and 0.25 SD units/year, 95 % CI 0.19–0.31 in the ON state). This measure was significantly more sensitive than the corresponding clinical ratings. Unexpectedly, average cycle duration decreased, indicating a faster cycle completion at later visits. Sequence-effect measures showed comparatively small longitudinal changes, with credible intervals generally overlapping zero.

For leg agility, the clinical MDS-UPDRS score showed little annual change in the OFF state (0.05 SD units/year, 95 % CI −0.02–0.12) and the ON state (0.00 SD units/year, 95 % CI −0.07–0.07). In contrast, several video-derived measures showed greater sensitivity to disease progression: Similar to finger tapping, hesitation-halts and hypokinesia measures worsened over time, indicating progressively smaller and more irregular movements. The most sensitive video-derived measure was average amplitude (0.32 SD units/year, 95 % CI 0.25–0.38 in the OFF state; and 0.21 SD units/year, 95 % CI 0.14–0.27 in the ON state), which was significantly more sensitive than the corresponding clinical ratings (difference of 0.27 SD units/year, 95 % CI 0.18–0.36 in the OFF state, and 0.21 SD units/year, 95 % CI 0.11–0.30 in the ON state). By contrast, average cycle duration decreased, indicating a faster cycle completion at later visits. Sequence-effect measures showed comparatively small longitudinal changes, with credible intervals generally overlapping zero.

The longitudinal decrease in average cycle duration was more pronounced between baseline and year 1 than between year 1 and year 2 for both finger tapping and leg agility (Supplementary Figure S9). Progression patterns for the least affected side were highly similar to those of the most affected side, as shown in Supplementary Figure S1. Full annual change for all four combinations of side and medication are presented in Supplementary Figures S3 and S4.

### Sensitivity to dopaminergic medication

The sensitivity of all video-derived measures to dopaminergic medication is shown in the right panels of Figures 3 and 4 for finger tapping and leg agility, respectively, for the most affected side.

The ON–OFF improvement in clinical MDS-UPDRS scores was 0.34 SD units, 95% CI 0.24– 0.43 for finger tapping and 0.21 SD units, 95% CI 0.13–0.29 for leg agility. Across both tasks, average cycle duration (bradykinesia) improved after medication intake (finger tapping: 0.19 SD units, 95% CI 0.10–0.29; leg agility: 0.30 SD units, 95% 0.22–0.38). For finger tapping, clinical ratings showed a significantly larger medication effect than the average cycle duration (posterior probability 0.99). For leg agility, the medication effect was numerically larger for average cycle duration, but the evidence for a difference was insufficient (difference of 0.09 SD units, 95%CI −0.02–0.20).

However, medication effects differed between finger-tapping and leg-agility tasks for average amplitude (hypokinesia). In finger tapping, amplitude improved following medication (0.11 SD units, 95% CI 0.01–0.20), whereas in leg agility it worsened (−0.17 SD units, 95% CI −0.26– −0.09), indicating faster but smaller movements. Sequence-effect and hesitation–halts measures showed little or no sensitivity to medication in finger tapping, with credible intervals including zero. In leg agility, most sequence-effect and hesitation–halts measures also showed no significant change; however, two hesitation-halts measures demonstrated small worsening after medication intake (CV of amplitude: −0.15 SD units, 95% CI −0.27–−0.04; CV of CAS: −0.13 SD units, 95% CI −0.24–−0.04).

We further examined the interaction between affected side and medication effects (*β*_6_). For both the clinical ratings and video-based measures, the ON-OFF differences were similar between both sides (Supplementary Figure S2).

### Trade-off between movement amplitude and cycle duration

The unexpected longitudinal improvement in cycle duration (bradykinesia) prompted further investigation into its underlying causes. We evaluated two potential explanations: a longitudinal shift in movement strategy prioritizing speed over amplitude, and increasing dopaminergic medication dosage (LEDD) over time. We also examined whether longitudinal changes in other motor characteristics were associated with improvements in cycle duration.

To examine a potential shift in movement strategy, we examined whether longitudinal changes in cycle duration were associated with changes in movement amplitude from baseline to two-year follow-up (Figure 5, top panels). Across both finger tapping and leg agility, improvements in cycle duration (faster movements) were associated with worsening movement amplitude (smaller movements) (leg agility: *ρ*_OFF_ = 0.55, *ρ*_ON_ = 0.61; finger tapping: *ρ*_OFF_ = 0.30, *ρ*_ON_ = 0.27; all *p <* 0.0001). The relationship between changes in amplitude and cycle duration was stable across successive intervals (baseline–year 1 and year 1–year 2; Supplementary Figure S7). In addition, a similar relationship was observed in the ON–OFF medication analysis (Figure 5, bottom panels), where improvements in cycle duration were accompanied by reductions in movement amplitude (leg agility: Spearman *ρ* = 0.49, *p <* 0.0001; finger tapping: *ρ* = 0.32, *p <* 0.0001). Together, these findings indicate a shift toward faster but smaller movements from the baseline assessment to follow-up assessments, observed in both finger tapping and leg agility but most pronounced for leg agility. In contrast, longitudinal changes in hesitation–halt measures generally showed weaker correlations with changes in cycle duration than changes in movement amplitude did, with the exception of the CV of amplitude in finger tapping (Supplementary Figures S5–S6).

**Figure 5:**
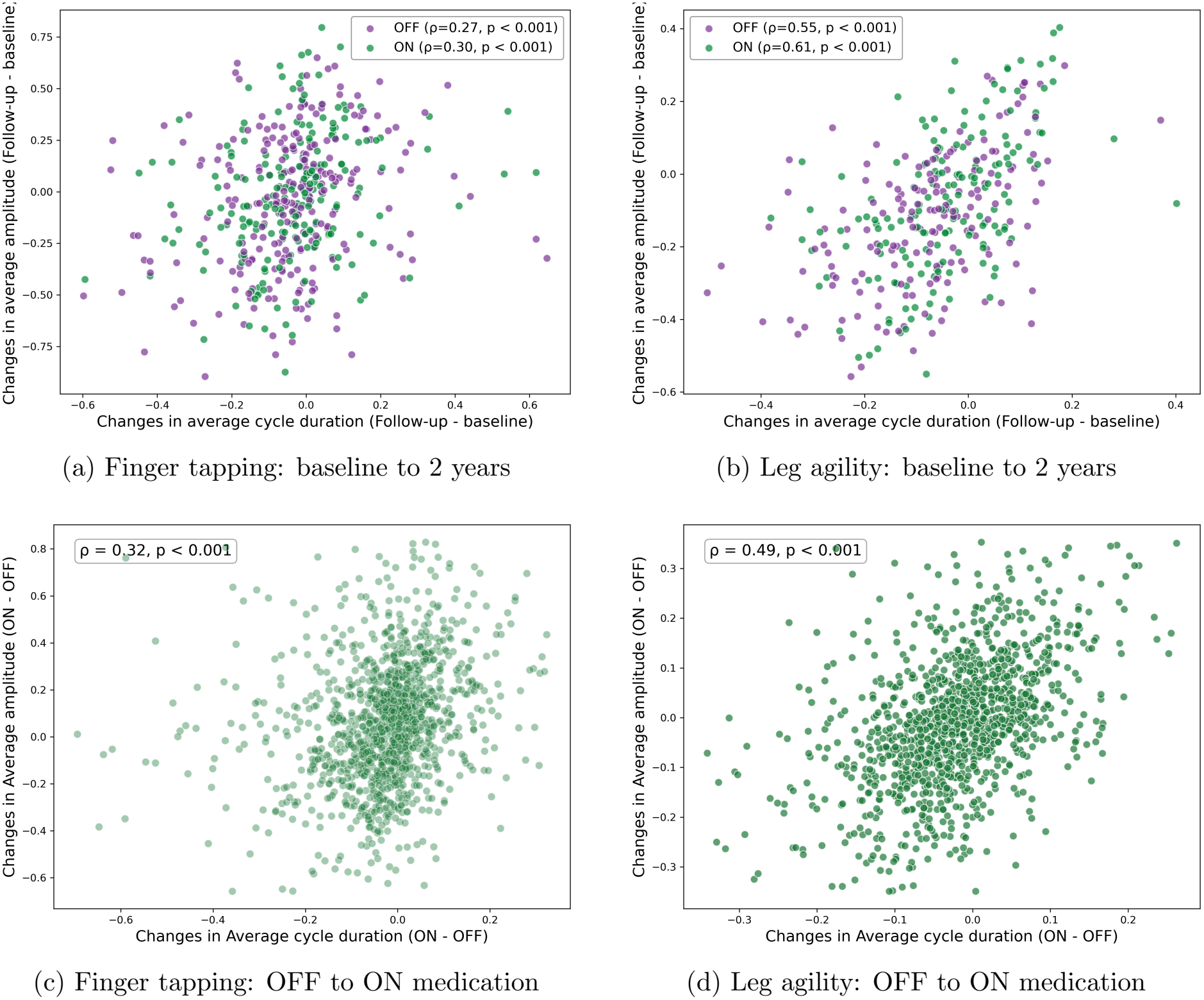
Relationship between changes in cycle duration and movement amplitude longitudinally (top) and after medication intake (bottom). Top row: changes from baseline to two-year follow-up for finger tapping and leg agility. Bottom row: changes from OFF to ON medication. Each point represents an observation, with change in average cycle duration shown on the x-axis and change in average movement amplitude on the y-axis. Negative changes in cycle duration indicate faster movement execution, whereas negative changes in amplitude indicate reduced movement extent. Across both longitudinal and medication-related changes, the relationship between cycle duration and amplitude suggests that faster movements were accompanied by smaller movement amplitudes.

To further investigate whether longitudinal changes in video-derived measures were associated with improvements in cycle duration, participants were stratified into tertiles based on their longitudinal change in average cycle duration: those with the greatest decreases in cycle duration (faster movements), those with intermediate changes, and those with the greatest increases in cycle duration (slower movements). Longitudinal progression slopes for all video-derived measures were then re-estimated within each tertile using the same modelling framework as in the primary analysis. In finger tapping, several measures of movement irregularity continued to show worsening across different patterns of change in cycle duration (Supplementary Table S1). The CV of CMS showed worsening across all three tertiles in both medication states, while the CVs of amplitude and CAS also showed worsening in multiple tertiles, including the upper tertile, representing participants with the greatest increases in cycle duration. For leg agility, worsening in movement irregularity was more pronounced in the lower and middle tertiles, whereas progression effects were less consistent in the upper tertile (Supplementary Table S2).

Finally, we examined whether the longitudinal improvement in cycle duration (bradykinesia) could be explained by increases in dopaminergic medication dosage over time. To this end, we assessed the association between changes in LEDD and changes in cycle duration from baseline to two-year follow-up. Similarly, correlations were generally negligible across successive intervals (baseline–year 1 and year 1–year 2; Supplementary Figure S8). The only exception was a modest negative correlation for leg agility in the OFF state between year 1 and year 2 (*ρ* = −0.22, *p <* 0.001), indicating that larger increases in LEDD were associated with shorter cycle durations. Overall, we found no consistent evidence of an association between increasing dopaminergic medication dosage and longitudinal improvements in cycle duration.

### Robustness analyses

Reducing the minimum eligible video duration from 10 to 8 seconds yielded largely consistent findings for disease progression and dopaminergic medication effects in both finger tapping and leg agility (Supplementary Figure S11).

The sensitivity of the video-derived and clinical measures to disease progression and dopaminergic medication, expressed as SRM, are presented in Supplementary Figures S9 and S10. Compared to the LME models, the SRMs showed broadly consistent patterns for both finger tapping and leg agility.

## Discussion

In this study, we used interpretable video-derived measures from upper- and lower-limb motor tasks to quantify both Parkinson’s disease progression and also the dopaminergic medication effects, and additionally to compare their sensitivity relative to clinical ratings. Three main findings emerged. First, video-derived measures were more sensitive than clinically based MDS-UPDRS ratings for detecting disease progression, but not for detecting short-term medication effects. Second, the response profiles of the measures differed between disease progression and medication effects, with hesitation-halt measures showing consistent worsening over time while demonstrating relatively little responsiveness to medication. Third, participants performed the movements faster but with smaller amplitudes over time. This suggests that changes in movement speed may partly reflect changes in participants’ movement strategies.

Across both tasks (finger tapping and leg agility), video-derived measures (particularly for hesitations-halts) showed greater sensitivity to disease progression than the MDS-UPDRS. Several factors may explain this. First, the video-based approach eliminates inter- and intra-rater variability in the evaluation of motor performance. Prior work has indicated relatively low reliability of the MDS-UPDRS to measure within-subject changes over time [12, 13, 14]. Consistent with this limitation, we observed relatively small longitudinal changes in MDS-UPDRS scores. Second, rather than combining multiple aspects of motor impairment into a single ordinal score(which is what the clinical scoring system does), the video-based approach offers continuous, multi-dimensional measures of motor performance, which allows to capture changes in specific motor characteristics without being constrained by the limited number of score levels. The importance of separately analysing the various components of the overall “bradykinesia complex” is also demonstrated by our present work: participants apparently opt for a trade-off between speed and amplitude, which is difficult to capture in a single overarching summary performance score.

For changes following dopaminergic medication (ON–OFF), however, the pattern was different. For finger tapping, the clinical rating showed a larger medication effect than the video-derived measures. For leg agility, there was no significant difference in sensitivity to medication between clinical rating and video-derived measures. The medication-response findings should nevertheless be interpreted cautiously. Clinical assessments were not blinded to medication state; the same assessor rated participants in the OFF and subsequent ON state and was therefore aware both of the treatment condition and of the preceding OFF rating. Because an improvement after dopaminergic medication would generally be expected, this may have introduced confirmation bias, potentially inflating the apparent ON–OFF change in the clinical ratings. This could be examined further by evaluating the sensitivity to medication based on blinded clinical ratings, for example by having independent raters score the video recordings without knowledge of medication state and previous rating.

Hesitation–halt measures, which quantify irregularity and interruptions in movement execution, showed consistent worsening over time in both finger tapping and leg agility, while demonstrating little sensitivity to dopaminergic medication. In contrast to a previous small-scale finger-tapping longitudinal study [7] that found no evidence of changes in movement irregularity, we observed worsening in several irregularity-based measures. The longitudinal worsening and limited medication responsiveness of these measures suggest that they may capture aspects of disease progression that are less influenced by short-term effects of dopaminergic medication. This observation is consistent with findings from gait research, where variability-based measures showed no response to dopaminergic treatment and were considered measures of disease progression [15]. Furthermore, longitudinal changes in hesitation–halt measures were generally less strongly associated with changes in movement speed than changes in movement amplitude were, except for the CV of amplitude in finger tapping. Consistent with this observation, the stratified analysis showed that several measures of movement irregularity in finger tapping continued to worsen across different patterns of change in cycle duration, including among participants with the greatest increases in cycle duration (slower movement). However, these findings were less consistent for leg agility. Together, these findings suggest that some measures of movement irregularity, particularly in finger tapping, may be less influenced by changes in movement speed, potentially supporting their utility for monitoring disease progression.

Bradykinesia quantified by average cycle duration showed a different pattern. Movements became faster after dopaminergic medication intake, as expected, but unexpectedly also became faster over time. This apparent longitudinal improvement is unlikely to represent true recovery of motor function. Moreover, we found no consistent relationship between changes in levodopa equivalent daily dose and changes in cycle duration, arguing against increasing medication dosages as the primary explanation for the observed decrease in cycle duration. Instead, our analyses suggest that it may arise from a shift in movement strategy. Across both tasks, longitudinal reductions in cycle duration (i.e. faster performance) were accompanied by reductions in movement amplitude, indicating a shift towards faster but also smaller movements. These findings are in line with another recent study of finger tapping [7], which also reported longitudinal reductions in cycle durations alongside reductions in movement amplitude. Whereas that study examined the longitudinal trajectories of these measures separately, our analysis directly demonstrated a significant association between changes in amplitude and cycle duration. In addition, we show that this association was present across the finger-tapping and leg-agility tasks, but more pronounced for leg agility than for finger tapping.

Whether this longitudinal shift in movement strategy reflects worsening of Parkinson’s disease or increasing familiarity with the motor task remains to be determined. One possible explanation is that disease progression reduces the ability to generate large-amplitude movements, with shorter cycle durations arising either from a compensatory emphasis on movement speed, or simply because smaller movements require less time to complete. Although this could explain our longitudinal findings (decreased cycle duration and amplitude), a compensatory shift in movement strategy is not supported by our observed ON-OFF changes. For finger tapping, movement amplitude was smaller in the OFF than in the ON state, but cycle duration was longer rather than shorter. In addition, for leg agility, movement amplitude was larger in the OFF state than in the ON state, arguing against reduced amplitude as the primary motor deficit in this task. Although acute dopaminergic effects do not necessarily mirror the adaptations occurring during longitudinal disease progression, these findings suggest that a compensatory decrease in cycle duration in response to reduced movement amplitude cannot fully explain the observed effects.

On the other hand, increasing familiarity with the motor task may also have contributed to the longitudinal reduction in cycle duration. In line with the explicit instructions of the MDS-UPDRS, participants were instructed to perform the movements both as fast and as large as possible, This means that participants must balance these partly competing objectives. During the initial assessment, participants may have performed the task more carefully and with greater conscious attention to producing sufficiently large movements, whereas with repeated exposure they may have shifted toward faster movements at the expense of amplitude. The longitudinal improvement was more pronounced in the first compared to the second year of follow-up, which is consistent with a familiarization effect. In addition, this explanation could account for the unexpected decrease in movement amplitude after medication intake for the leg agility task. Similar learning effects have been described in other motor assessments, including postural and perturbation-based tasks, in which repeated exposure changes performance in the absence of changes in disease severity [16, 17].

More broadly, these findings highlight a methodological challenge in task-based motor assessment. During MDS-UPDRS tasks, participants may prioritize one component of performance over another, such as speed over amplitude. Consequently, changes in an individual measure may reflect both disease-related impairment and adaptation in task-execution strategy. Future studies could reduce the influence of task familiarization by including a familiarization period before the baseline assessment. In addition, future studies could explicitly characterize the effects of task execution strategy by asking participants to perform the tasks under different instructions, for example by emphasizing speed in one condition and amplitude in another. Such experiments could support the development of models that disentangle disease-related motor impairment from strategy adaptation, thereby improving the interpretability and robustness of video-derived longitudinal measures. Additionally, these observations on adaptive performance strategies emphasize the importance of having objective assessments of real-life motor performance, under naturalistic circumstances that are not dependent on task instructions. Body-worn sensors or smart homes equipped with sensors offer great promise in this regard [18, 19].

Sequence-effect measures showed little evidence of longitudinal change or dopaminergic medication effects. This may be because sequence effects are not expressed as a consistent decline across the entire task, but rather occur at a smaller, within-task timescale. In our previous validation studies [8, 9], we similarly observed that global slopes across the full task did not strongly capture sequence effects, possibly because brief periods of progressive decrement are followed by partial recovery. These local fluctuations may instead be reflected in the hesitation–halt measures.

This study has several limitations. First, clinical MDS-UPDRS ratings in the OFF and ON medication states were performed by the same assessor, who was aware of medication state and the preceding OFF rating. This may have introduced expectation bias and potentially inflated estimates of clinical sensitivity to dopaminergic medication effects. Second, all analyses were performed within a single-center cohort, and external validation in independent datasets is needed to assess generalizability across populations and recording setups. Third, the videos were collected during an in-clinic assessment; therefore, the performance of these measures in unsupervised home recordings remains to be established. Fourth, some measures were likely influenced by task familiarization and strategy shifts. Future studies should therefore consider incorporating structured familiarization procedures and explicitly modeling speed–amplitude trade-offs when interpreting longitudinal motor change.

This study substantially extends the emerging evidence for video-based monitoring of Parkinsonian bradykinesia. Previous longitudinal work provided proof of concept in small cohorts, focusing on finger tapping in the OFF-medication state. By analysing 5,999 videos from 419 individuals across three annual visits, the present study demonstrates that the sensitivity of interpretable video-derived measures to disease progression extends across upper- and lower-limb tasks and both OFF- and ON-medication states. The joint modelling framework additionally allowed direct quantitative comparison with clinical ratings, while the multidomain analysis revealed that different components of the bradykinesia complex follow distinct trajectories and differ in their response to dopaminergic medication. To facilitate reproducibility, independent validation, and broader adoption, we have made the video-processing pipeline openly available through tappyPD repository, enabling researchers to extract interpretable motor measures from video recordings of standardized movement tasks. Together, our findings support the use of interpretable video-derived measures for longitudinal monitoring, which may be particularly valuable for providing more sensitive endpoints in disease-modifying clinical trials.

## Data sharing

Data from the Personalized Parkinson Project used in the present study were retrieved from the PEP database. The PPP data are available upon request via. More details on the procedure can be found on the website: www.personalizedparkinsonproject.com/home. To protect participant privacy, only face-blurred video data will be shared through this procedure, in line with the informed consent from study participants. In addition, all measures extracted from signals will be made available to facilitate reproducibility and reuse of the proposed methods.

## Code availability

All analyses were performed using Python 3.12.3 and R. Bayesian linear mixed-effects models were implemented using the brms package (version 2.23.0) in R. The computer vision pipeline for quantifying motor characteristics is publicly available as tappyPD, an open-source repository released under the Apache License 2.0 license, at https://github.com/biomarkersParkinson/tappyPD.

## Acknowledgements

This work was financially supported by the Dutch Research Council Long-Term Program (project #KICH3.LTP.20.006, financed by the Dutch Research Council, Verily, and the Dutch Ministry of Economic Affairs and Climate Policy), Stichting Woelse Waard and the Dutch Ministry of Education, Culture and Science (through the Sector Plan for Medical and Health Sciences). Michael Tangermann received support from the DBI2 project (024.005.022, Gravitation), which is financed by the Dutch Ministry of Education (OCW) via the Dutch Research Council (NWO), from the Dareplane collaboration project which is co-funded by PPP Allowance awarded by Health Holland, Top Sector Life Sciences & Health, and by a contribution from the Dutch Brain Foundation.

## Contributors

**Tahereh Zarrat Ehsan**: Writing – original draft, Data curation, Methodology, Software, Visualization. **Michael Tangermann**: Conceptualization, Methodology, Project administration, Supervision, Writing – review & editing. **SooYoon Shin**: Writing – review & editing. **Bastiaan R. Bloem**: Conceptualization, Methodology, Project administration, Supervision, Writing – review & editing. **Luc J. W. Evers**: Conceptualization, Methodology, Project administration, Supervision, Writing – review & editing.

## Declaration of interests

**Tahereh Zarrat Ehsan, Michael Tangermann, SooYoon Shin** and **Luc J. W. Evers** declare no competing interests. **Bastiaan R. Bloem** serves as the co-Editor in Chief for the *Journal of Parkinson’s Disease*, serves on the editorial board of *Practical Neurology* and *Digital measures*, has received fees from serving on the scientific advisory board for the Critical Path Institute, Gyenno Science, MedRhythms, UCB, Kyowa Kirin and Zambon (paid to the Institute), has received fees for speaking at conferences from AbbVie, Bial, Biogen, GE Healthcare, Oruen, Roche, UCB and Zambon (paid to the Institute), and has received research support from Biogen, Cure Parkinson’s, Davis Phinney Foundation, Edmond J. Safra Foundation, Fred Foundation, Gatsby Foundation, Hersenstichting Nederland, Horizon 2020, IRLAB Therapeutics, Maag Lever Darm Stichting, Michael J. Fox Foundation, Ministry of Agriculture, Ministry of Economic Affairs & Climate Policy, Ministry of Health, Welfare and Sport, Netherlands Organization for Scientific Research (ZonMw), Not Impossible, Parkinson Vereniging, Parkinson’s Foundation, Parkinson’s UK, Stichting Alkemade-Keuls, Stichting Parkinson NL, Stichting Woelse Waard, Health Holland / Topsector Life Sciences and Health, UCB, Verily Life Sciences, Roche and Zambon. Prof. Bloem does not hold any stocks or stock options connected to PD or his activities.

## Notes

### Competing Interest Statement

B.R.B. serves as the co-Editor in Chief for the Journal of Parkinson's Disease, serves on the editorial board of Practical Neurology and Digital measures, has received fees from serving on the scientific advisory board for the Critical Path Institute, Gyenno Science, MedRhythms, UCB, Kyowa Kirin and Zambon (paid to the Institute), has received fees for speaking at conferences from AbbVie, Bial, Biogen, GE Healthcare, Oruen, Roche, UCB and Zambon (paid to the Institute), and has received research support from Biogen, Cure Parkinson's, Davis Phinney Foundation, Edmond J. Safra Foundation, Fred Foundation, Gatsby Foundation, Hersenstichting Nederland, Horizon 2020, IRLAB Therapeutics, Maag Lever Darm Stichting, Michael J. Fox Foundation, Ministry of Agriculture, Ministry of Economic Affairs & Climate Policy, Ministry of Health, Welfare and Sport, Netherlands Organization for Scientific Research (ZonMw), Not Impossible, Parkinson Vereniging, Parkinson's Foundation, Parkinson's UK, Stichting Alkemade-Keuls, Stichting Parkinson NL, Stichting Woelse Waard, Health Holland / Topsector Life Sciences and Health, UCB, Verily Life Sciences, Roche and Zambon. Prof. Bloem does not hold any stocks or stock options connected to PD or his activities. All other authors declare no competing interests.

### Clinical Protocols

https://doi.org/10.1186/s12883-019-1394-3

### Author Declarations

The Medical Research Ethics Committee of the Arnhem-Nijmegen region (Commissie Mensgebonden Onderzoek regio Arnhem-Nijmegen), based at Radboud University Medical Center, Nijmegen, the Netherlands, granted ethical approval for the Personalized Parkinson Project (reference number 2016-2934; NL59694.091.17). All participants provided informed consent prior to enrollment.

## References

[1] Y. Luo, L. Qiao, M. Li, X. Wen, W. Zhang, X. Li, Global, regional, national epidemiology and trends of parkinson’s disease from 1990 to 2021: findings from the global burden of disease study 2021, Frontiers in aging neuroscience 16 (2025) 1498756.

[2] B. R. Bloem, M. S. Okun, C. Klein, Parkinson’s disease, The Lancet 397 (10291) (2021) 2284–2303.

[3] M. J. Armstrong, M. S. Okun, Diagnosis and treatment of parkinson disease: a review, Jama 323 (6) (2020) 548–560.

[4] G. Paparella, M. De Riggi, A. Cannavacciuolo, D. Birreci, D. Costa, L. Angelini, D. Alunni Fegatelli, A. Fasano, A. J. Espay, M. Bologna, Analyzing the ‘bradykinesia complex’in parkinson’s disease, Movement Disorders (2025).

[5] L. Kenny, Z. Azizi, K. Moore, M. Alcock, S. Heywood, A. Jonsson, K. McGrath, M. J. Foley, B. Sweeney, S. O’Sullivan, et al., Inter-rater reliability of hand motor function assessment in parkinson’s disease: Impact of clinician training, Clinical Parkinsonism & Related Disorders 11 (2024) 100278.

[6] P. M. Pecoraro, L. Marsili, A. J. Espay, M. Bologna, L. di Biase, Computer vision technologies in movement disorders: a systematic review, Movement Disorders Clinical Practice 12 (9) (2025) 1229–1243.

[7] G. Acevedo, F. Lange, J. K. Wong, D. E. Vaillancourt, D. L. Guarin, Tracking the longitudinal progression of bradykinesia in parkinson’s disease from videos using visionmd, Journal of Parkinson’s Disease (2026) 1877718X261448385.

[8] T. Zarrat Ehsan, M. Tangermann, K. C. Ho, B. R. Bloem, L. J. Evers, Video-based quantification of leg agility in parkinson’s disease and its relationship to upper extremity motor impairments, npj Parkinson’s Disease (2026).

[9] T. Z. Ehsan, M. Tangermann, Y. Güçlütürk, B. R. Bloem, L. J. Evers, Interpretable and granular video-based quantification of motor characteristics from the finger tapping test in parkinson disease, arXiv preprint 2506.18925 (2025).

[10] B. R. Bloem, W. Marks Jr, A. Silva de Lima, M. L. Kuijf, T. Van Laar, B. P. Jacobs, M. M. Verbeek, R. C. Helmich, B. P. Van De Warrenburg, L. J. Evers, et al., The personalized parkinson project: examining disease progression through broad biomarkers in early parkinson’s disease, BMC neurology 19 (1) (2019) 160.

[11] P.-C. Bürkner, brms: An r package for bayesian multilevel models using stan, Journal of statistical software 80 (2017) 1–28.

[12] L. J. Evers, J. H. Krijthe, M. J. Meinders, B. R. Bloem, T. M. Heskes, Measuring parkinson’s disease over time: the real-world within-subject reliability of the mds-updrs, Movement Disorders 34 (10) (2019) 1480–1487.

[13] A. Regnault, B. Boroojerdi, J. Meunier, M. Bani, T. Morel, S. Cano, Does the mds-updrs provide the precision to assess progression in early parkinson’s disease? learnings from the parkinson’s progression marker initiative cohort, Journal of neurology 266 (8) (2019) 1927–1936.

[14] A. Mirelman, J. Volkov, A. Salomon, E. Gazit, A. Nieuwboer, L. Rochester, S. Del Din, L. Avanzino, E. Pelosin, B. R. Bloem, et al., Digital mobility measures: a window into real-world severity and progression of parkinson’s disease, Movement Disorders 39 (2) (2024) 328–338.

[15] J. H. Shin, R. Yu, M. K. Kang, C. Y. Lee, K. A. Woo, H. jin Chang, H.-J. Kim, J. Lee, B. Jeon, High preoperative gait variability is a prognostic predictor of gait and balance in parkinson disease patients with deep brain stimulation, Parkinsonism & Related Disorders 100 (2022) 1–5.

[16] C. Lu, K. H. Louie, A. M. Stutz, C. D. MacKinnon, S. E. Cooper, Postural instability in parkinson’s disease assessed with clinical “pull test” and standardized postural perturbations: effect of medication and body weight support, Journal of neurology 270 (1) (2023) 386–393.

[17] S. P. Holm, A. M. Wolfer, G. H. Pointeau, F. Lipsmeier, M. Lindemann, Practice effects in performance outcome measures in patients living with neurologic disorders–a systematic review, Heliyon 8 (8) (2022).

[18] K.-M. Giannakopoulou, I. Roussaki, K. Demestichas, Internet of things technologies and machine learning methods for parkinson’s disease diagnosis, monitoring and management: a systematic review, Sensors 22 (5) (2022) 1799.

[19] M. Raza, M. Awais, N. Singh, M. Imran, S. Hussain, Intelligent iot framework for indoor healthcare monitoring of parkinson’s disease patient, IEEE Journal on Selected Areas in Communications 39 (2) (2020) 593–602.

