## Supplementary Material for "Video-based digital measures are more sensitive than clinical ratings for monitoring progression of the bradykinesia complex in early Parkinson’s disease"

### 1 Bayesian comparison of video-derived measures and MDS-UPDRS ratings

For each video-based biomarker, comparison with the corresponding MDS–UPDRS score was performed using a bivariate Bayesian linear mixed-effects model in which both outcomes were jointly modeled under the same fixed- and random-effects structure. Let $k \in \{\text{feat}, \text{updrs}\}$ index the digital biomarker and the clinical score, respectively. Bayesian inference targets the joint posterior distribution

$$p(\boldsymbol{\theta} \mid \mathcal{D}) \propto p(\mathcal{D} \mid \boldsymbol{\theta})\, p(\boldsymbol{\theta}),$$

where $\boldsymbol{\theta}$ denotes all model parameters and $\mathcal{D}$ denotes the observed data. Posterior inference was performed using Markov chain Monte Carlo (MCMC) sampling, yielding posterior draws $\{\boldsymbol{\theta}^{(r)}\}_{r=1}^{R}$.

Let $\beta_{\text{time},k}$ denote the population-level time-slope parameter for outcome $k$ under a given reference condition. To compare sensitivity to disease progression between the digital biomarker and MDS–UPDRS, we defined the posterior contrast

$$\Delta_{\text{time}} = \eta\, \beta_{\text{time,feat}} - \beta_{\text{time,updrs}},$$

where $\eta \in \{+1, -1\}$ encodes the expected direction of change of the digital biomarker with worsening disease. The sign of $\eta$ was assigned based on the expected clinical behavior of each biomarker (e.g., $\eta = -1$ for amplitude-related features and $\eta = +1$ for hesitation or interruption-related features). Positive values of $\Delta_{\text{time}}$ indicate that the digital biomarker exhibits a greater progression-related change per year, in the expected direction, than the clinical score.

Analogously, let $\beta_{\text{med},k}$ denote the population-level medication-related fixed effect for outcome $k$ under the same reference condition. Sensitivity to dopaminergic medication was assessed using the posterior contrast

$$\Delta_{\text{med}} = \xi\, \beta_{\text{med,feat}} - \beta_{\text{med,updrs}},$$

where $\xi \in \{+1, -1\}$ encodes the expected direction of medication response for the digital biomarker. Positive values of $\Delta_{\text{med}}$ indicate that the digital biomarker shows a greater medication-related effect than the MDS–UPDRS score.

Evidence for greater sensitivity of the digital biomarker relative to the clinical score was quantified using posterior probabilities derived from the MCMC samples. Specifically, for a generic contrast $\Delta \in \{\Delta_{\text{time}}, \Delta_{\text{med}}\}$, we computed

$$\Pr(\Delta > 0 \mid \mathcal{D}) \approx \frac{1}{R} \sum_{r=1}^{R} \mathbf{1}\left\{\Delta^{(r)} > 0\right\},$$

where $\Delta^{(r)}$ denotes the value of the contrast computed from the $r$-th posterior draw, $\mathbf{1}\{\cdot\}$ is the indicator function, and $R$ denotes the number of retained MCMC posterior samples. These posterior probabilities provide a direct, uncertainty-aware measure of the strength of evidence that a given video-based biomarker exhibits greater sensitivity to disease progression or dopaminergic medication than the MDS-UPDRS score. For visualization purposes, Bayesian probabilities derived from these posterior probabilities were used to assign significance markers in figures and tables. These probabilities were computed from the posterior distribution of each contrast as the fraction of MCMC samples in which the contrast was greater than zero.

Table S1: **Finger tapping: longitudinal progression slopes stratified by change in cycle duration.** Standardized annual slopes (SD units/year) for the most affected side are reported as posterior estimates (95% credible intervals), separately for OFF- and ON-medication states. Participants were stratified into tertiles based on their longitudinal changes in average cycle duration: lower (greatest decreases), middle (intermediate changes), and upper (greatest increases). For ease of interpretation, effect directions were aligned such that positive longitudinal effects represented worsening. CAS, cycle-average speed; CMS, cycle-maximum speed; CV, coefficient of variation.

| | Lower tertile | | Middle tertile | | Upper tertile | |
| --- | --- | --- | --- | --- | --- | --- |
| **Measure** | **OFF** | **ON** | **OFF** | **ON** | **OFF** | **ON** |
| MDS-UPDRS | 0.05 (−0.06, 0.15) | 0.14 (0.03, 0.26) | 0.04 (−0.06, 0.15) | 0.14 (0.03, 0.25) | 0.03 (−0.07, 0.13) | 0.08 (−0.02, 0.19) |
| Average amplitude | 0.21 (0.09, 0.32) | 0.19 (0.07, 0.31) | 0.02 (−0.07, 0.11) | 0.01 (−0.08, 0.09) | −0.08 (−0.17, 0.03) | −0.08 (−0.19, 0.03) |
| Average cycle duration | −0.57 (−0.70, −0.43) | −0.25 (−0.40, −0.11) | −0.07 (−0.11, −0.03) | −0.08 (−0.12, −0.03) | 0.31 (0.20, 0.41) | 0.07 (−0.04, 0.18) |
| Average CAS | −0.30 (−0.39, −0.20) | −0.21 (−0.32, −0.11) | −0.08 (−0.16, 0.002) | −0.07 (−0.17, 0.02) | 0.16 (0.05, 0.26) | −0.01 (−0.12, 0.11) |
| Average CMS | 0.07 (−0.04, 0.18) | 0.12 (−0.004, 0.24) | 0.13 (0.04, 0.22) | 0.16 (0.06, 0.25) | 0.17 (0.06, 0.29) | 0.12 (−0.002, 0.24) |
| Amplitude slope | 0.12 (−0.01, 0.26) | 0.08 (−0.07, 0.22) | −0.03 (−0.11, 0.06) | −0.05 (−0.15, 0.04) | 0.21 (0.07, 0.36) | 0.13 (−0.02, 0.28) |
| Speed slope | 0.17 (0.02, 0.31) | 0.22 (0.08, 0.38) | −0.003 (−0.09, 0.09) | −0.07 (−0.17, 0.03) | 0.02 (−0.11, 0.15) | 0.04 (−0.10, 0.19) |
| Cycle duration slope | 0.21 (−0.14, 0.56) | 0.25 (−0.10, 0.59) | −0.005 (−0.01, 0.004) | −0.01 (−0.02, 0.003) | −0.004 (−0.08, 0.07) | −0.06 (−0.14, 0.02) |
| CV of amplitude | 0.39 (0.27, 0.51) | 0.33 (0.20, 0.45) | 0.10 (0.01, 0.18) | 0.13 (0.04, 0.23) | 0.10 (−0.003, 0.21) | 0.19 (0.08, 0.30) |
| CV of cycle duration | 0.11 (−0.02, 0.24) | 0.13 (−0.002, 0.26) | −0.07 (−0.16, 0.02) | −0.08 (−0.17, 0.01) | 0.18 (0.03, 0.33) | 0.08 (−0.07, 0.23) |
| CV of CAS | 0.22 (0.10, 0.35) | 0.17 (0.04, 0.31) | 0.03 (−0.06, 0.12) | 0.000 (−0.09, 0.09) | 0.16 (0.04, 0.28) | 0.20 (0.07, 0.33) |
| CV of CMS | 0.31 (0.19, 0.42) | 0.25 (0.13, 0.37) | 0.13 (0.04, 0.22) | 0.20 (0.10, 0.29) | 0.31 (0.19, 0.43) | 0.36 (0.22, 0.49) |
| Number of interruptions | 0.17 (0.06, 0.29) | 0.15 (0.03, 0.27) | −0.01 (−0.14, 0.11) | −0.02 (−0.16, 0.11) | −0.02 (−0.14, 0.10) | 0.11 (−0.03, 0.24) |

Table S2: **Leg agility: longitudinal progression slopes stratified by change in cycle duration.** Standardized annual slopes (SD units/year) for the most affected side are reported as posterior estimates (95% credible intervals), separately for OFF- and ON-medication states. Participants were stratified into tertiles based on their longitudinal changes in average cycle duration: lower (greatest decreases), middle (intermediate changes), and upper (greatest increases). For ease of interpretation, effect directions were aligned such that positive longitudinal effects represented worsening. CAS, cycle-average speed; CMS, cycle-maximum speed; CV, coefficient of variation.

| | Lower tertile | | Middle tertile | | Upper tertile | |
| --- | --- | --- | --- | --- | --- | --- |
| **Measure** | **OFF** | **ON** | **OFF** | **ON** | **OFF** | **ON** |
| MDS-UPDRS | −0.02 (−0.17, 0.13) | −0.07 (−0.21, 0.08) | 0.00 (−0.13, 0.12) | −0.09 (−0.22, 0.03) | 0.11 (−0.04, 0.25) | 0.05 (−0.09, 0.19) |
| Average amplitude | 0.67 (0.55, 0.79) | 0.48 (0.36, 0.61) | 0.27 (0.17, 0.36) | 0.23 (0.13, 0.32) | −0.01 (−0.14, 0.13) | −0.07 (−0.20, 0.06) |
| Average cycle duration | −0.78 (−0.90, −0.66) | −0.48 (−0.60, −0.35) | −0.19 (−0.27, −0.12) | −0.12 (−0.20, −0.04) | 0.29 (0.14, 0.43) | 0.20 (0.06, 0.35) |
| Average CAS | 0.34 (0.25, 0.44) | 0.28 (0.18, 0.38) | 0.20 (0.09, 0.30) | 0.22 (0.11, 0.33) | 0.08 (−0.04, 0.21) | −0.003 (−0.13, 0.13) |
| Average CMS | 0.47 (0.37, 0.58) | 0.37 (0.26, 0.48) | 0.26 (0.15, 0.36) | 0.26 (0.16, 0.37) | 0.08 (−0.04, 0.21) | 0.01 (−0.11, 0.14) |
| Amplitude slope | −0.004 (−0.15, 0.14) | −0.05 (−0.20, 0.10) | 0.07 (−0.05, 0.18) | 0.01 (−0.11, 0.13) | −0.05 (−0.20, 0.11) | 0.09 (−0.07, 0.24) |
| Speed slope | −0.03 (−0.16, 0.11) | −0.02 (−0.17, 0.12) | 0.06 (−0.06, 0.18) | 0.03 (−0.09, 0.16) | 0.06 (−0.10, 0.21) | 0.10 (−0.07, 0.26) |
| Cycle duration slope | −0.03 (−0.13, 0.07) | 0.08 (−0.02, 0.18) | 0.03 (−0.07, 0.12) | 0.07 (−0.03, 0.17) | 0.07 (−0.13, 0.28) | 0.06 (−0.15, 0.28) |
| CV of amplitude | 0.40 (0.27, 0.53) | 0.21 (0.07, 0.35) | 0.25 (0.14, 0.37) | 0.13 (0.02, 0.25) | 0.04 (−0.12, 0.20) | 0.03 (−0.13, 0.20) |
| CV of cycle duration | 0.16 (0.03, 0.30) | 0.18 (0.04, 0.32) | 0.11 (−0.02, 0.23) | 0.04 (−0.09, 0.18) | 0.01 (−0.18, 0.21) | 0.14 (−0.06, 0.35) |
| CV of CAS | 0.41 (0.29, 0.53) | 0.23 (0.11, 0.36) | 0.24 (0.12, 0.36) | 0.16 (0.03, 0.28) | 0.06 (−0.09, 0.22) | 0.08 (−0.09, 0.25) |
| CV of CMS | 0.18 (0.05, 0.30) | 0.03 (−0.10, 0.16) | 0.20 (0.08, 0.32) | 0.11 (−0.01, 0.24) | 0.14 (−0.005, 0.29) | 0.11 (−0.05, 0.27) |
| Number of interruptions | 0.19 (0.06, 0.32) | 0.26 (0.12, 0.39) | 0.07 (−0.07, 0.21) | 0.05 (−0.09, 0.20) | 0.05 (−0.11, 0.21) | 0.03 (−0.13, 0.20) |

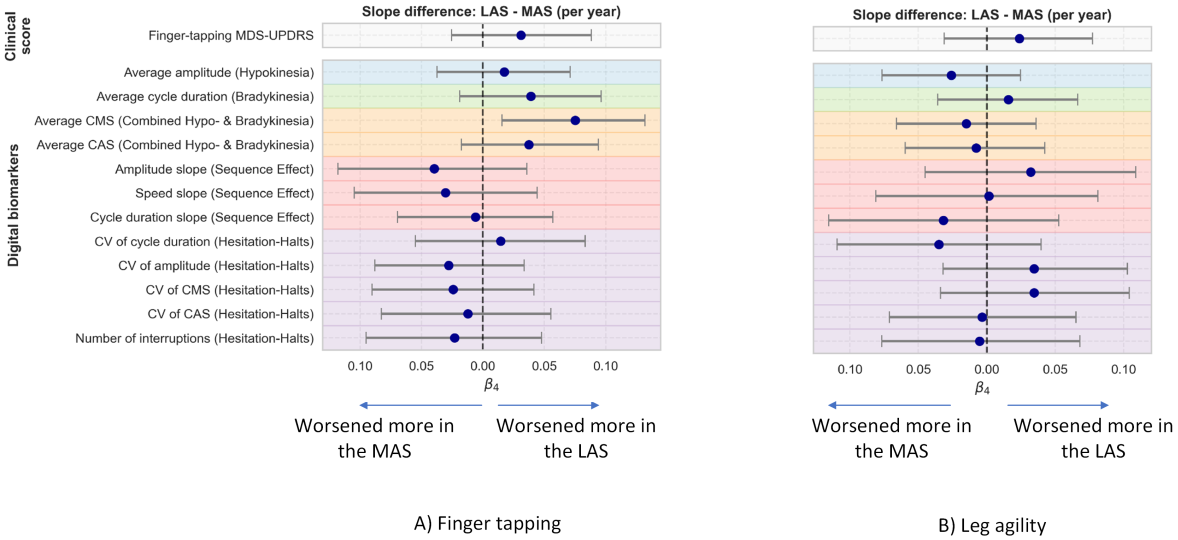


Figure S1: **Comparison of longitudinal progression between the most and least affected sides.** Differences in standardized annual rates of change between the least affected side (LAS) and the most affected side (MAS) for video-derived measures and MDS-UPDRS ratings. MAS and LAS were defined at baseline and retained across subsequent visits.

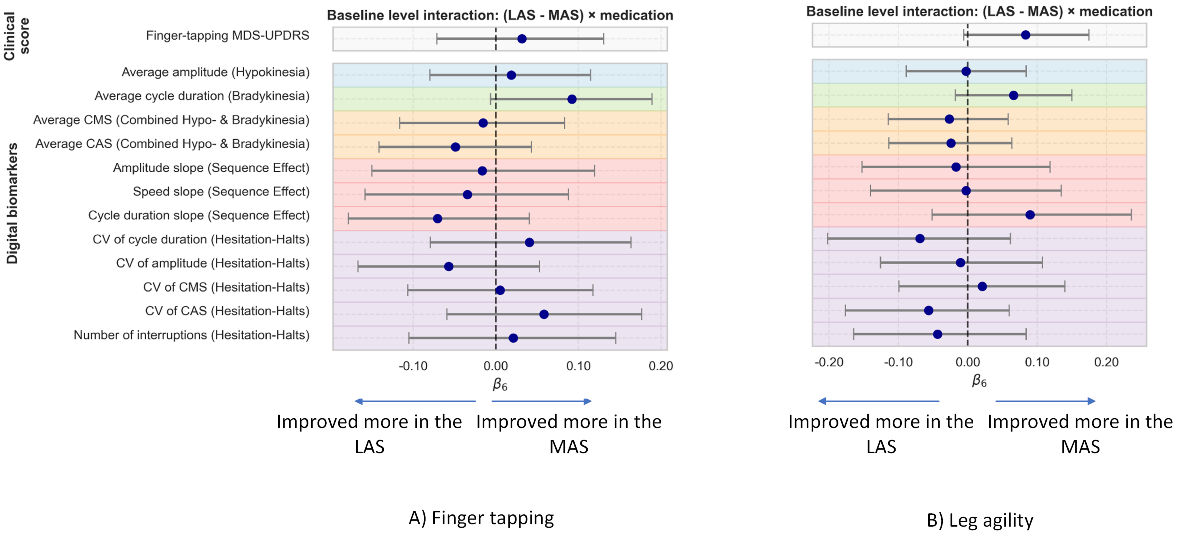


Figure S2: **Comparison of dopaminergic medication effects between the most and least affected sides.** Differences in standardized ON–OFF medication effects between the least affected side (LAS) and the most affected side (MAS) at baseline, estimated for video-derived measures and MDS-UPDRS ratings. MAS and LAS were defined at baseline and retained across subsequent visits.

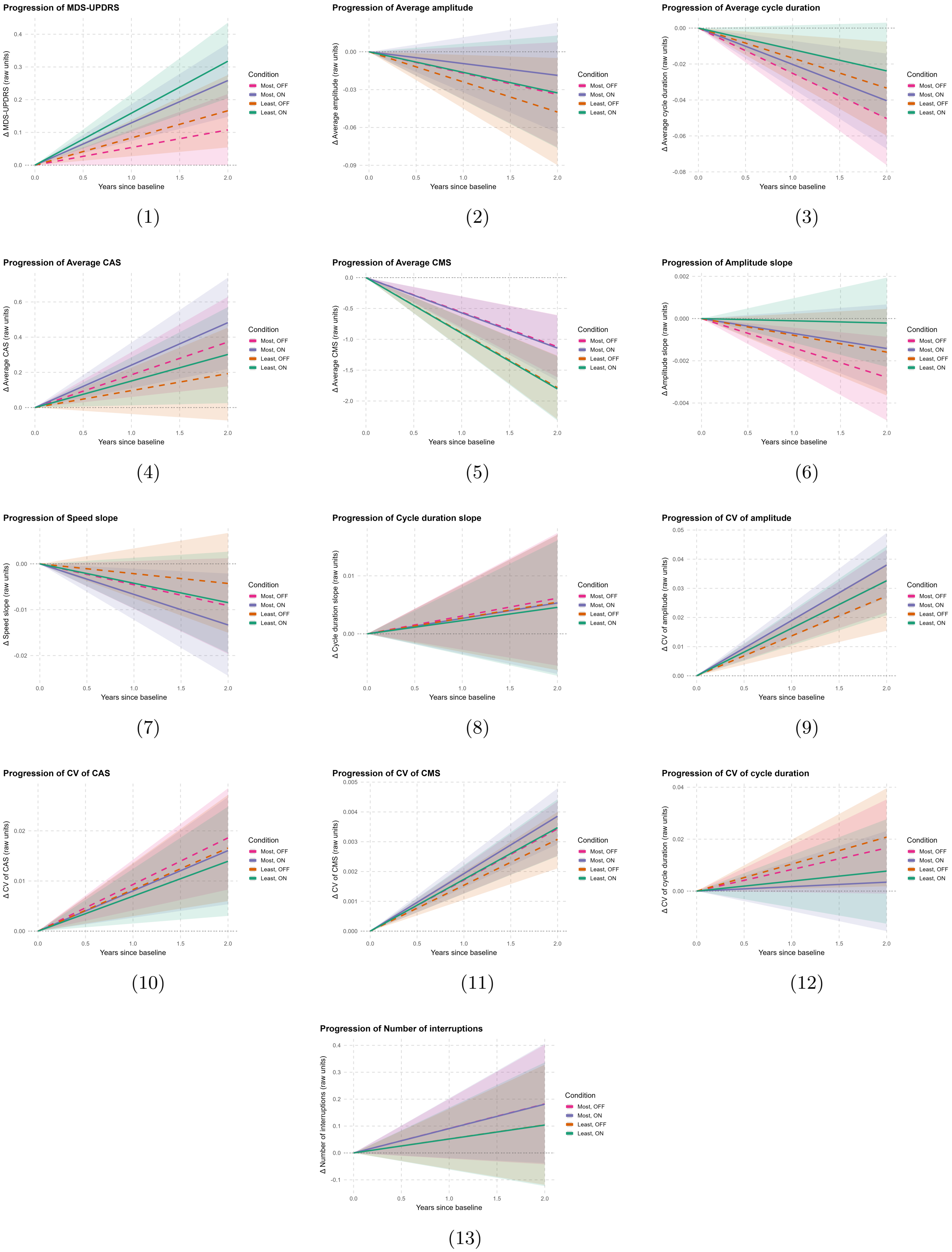


Figure S3: **Longitudinal changes in finger-tapping measures over two years.** Estimated slopes across time based on the estimated fixed effects from the Bayesian linear mixed-effects models. The resulting differences were multiplied by the standard deviation of the original measure to convert them from standardized to original measurement units. Lines represent the posterior mean, and shaded areas indicate 95% Bayesian credible intervals, calculated from the 2.5th and 97.5th percentiles of the posterior distribution.

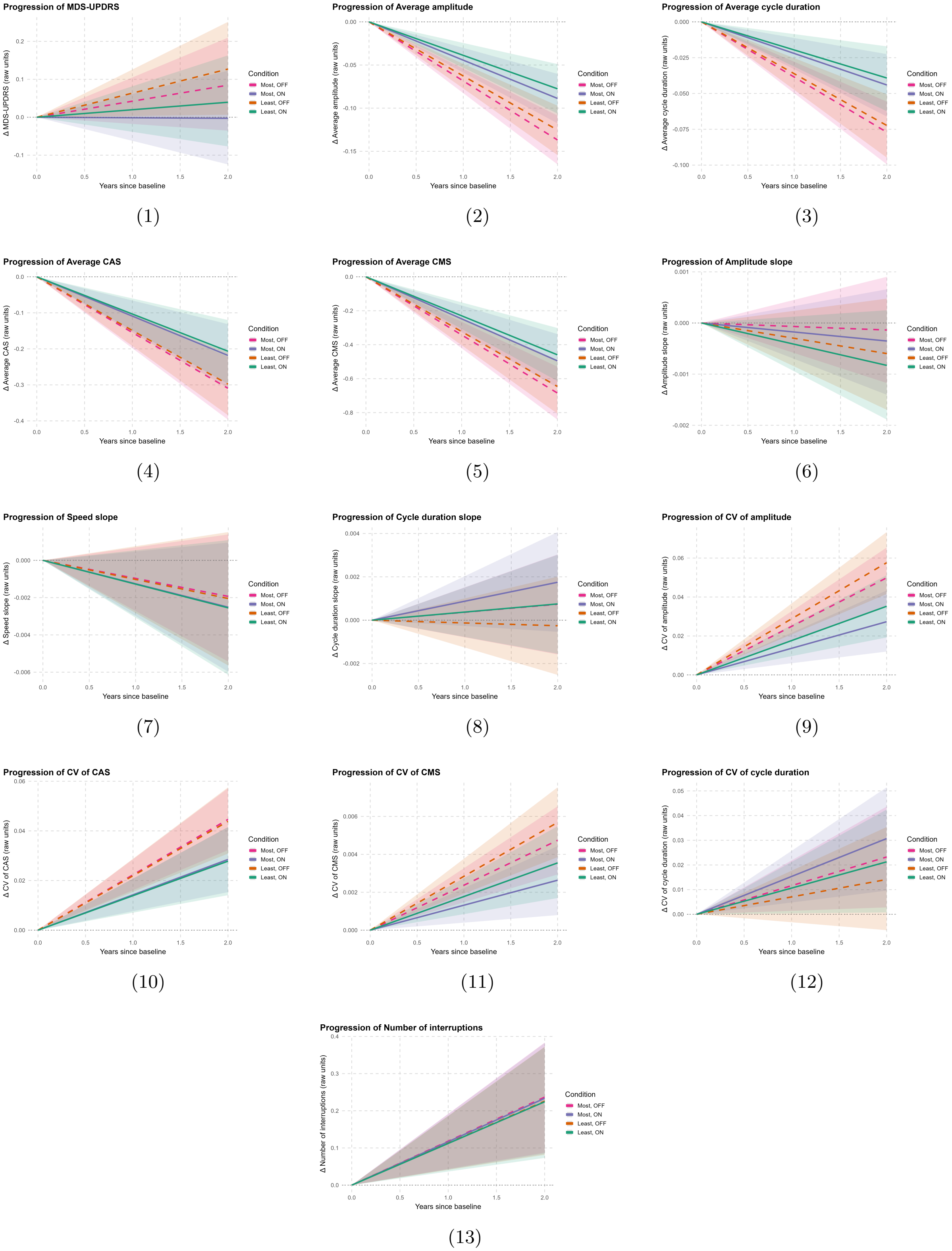


Figure S4: **Longitudinal changes in leg-agility measures over two years.** Estimated slopes across time based on the estimated fixed effects from the Bayesian linear mixed-effects models. The resulting differences were multiplied by the standard deviation of the original measure to convert them from standardized to original measurement units. Lines represent the posterior mean, and shaded areas indicate 95% Bayesian credible intervals, calculated from the 2.5th and 97.5th percentiles of the posterior distribution.

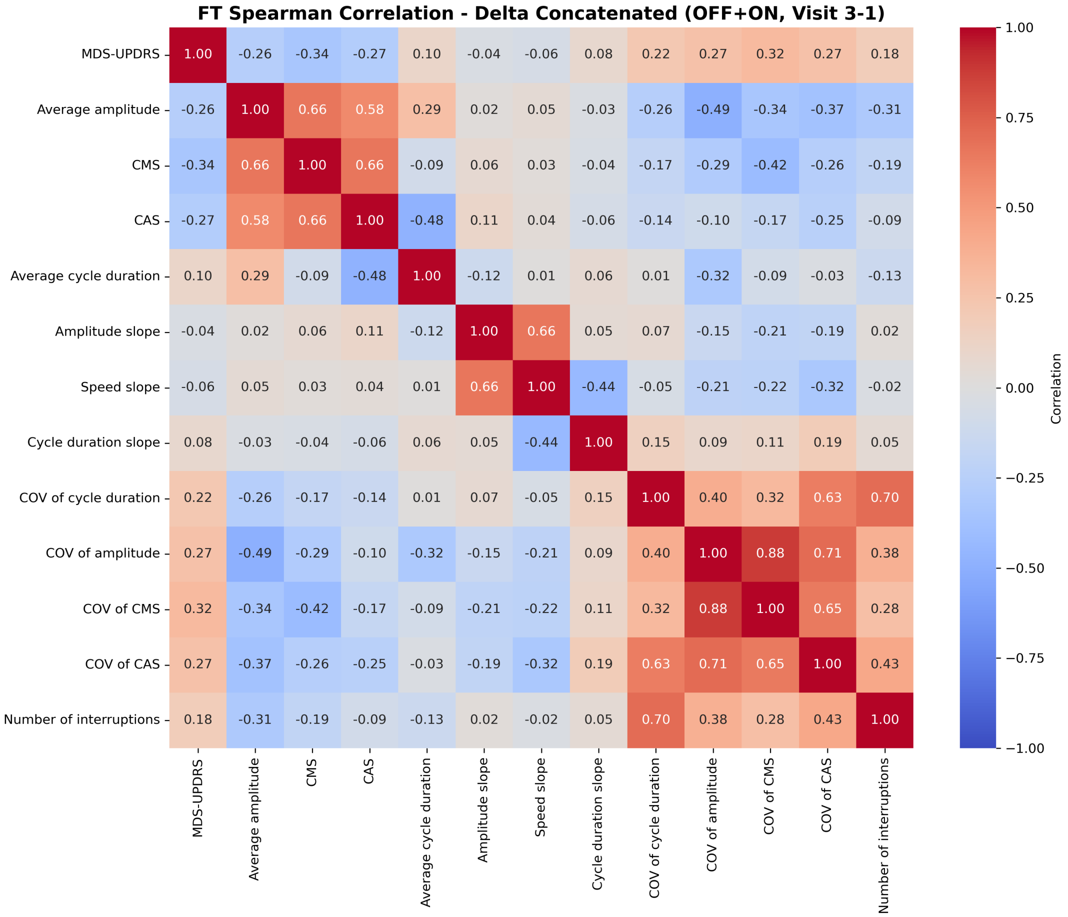


Figure S5: **Spearman correlations between longitudinal changes in finger-tapping measures.** Correlation matrix of changes in video-derived motor measures between baseline and two-year follow-up.

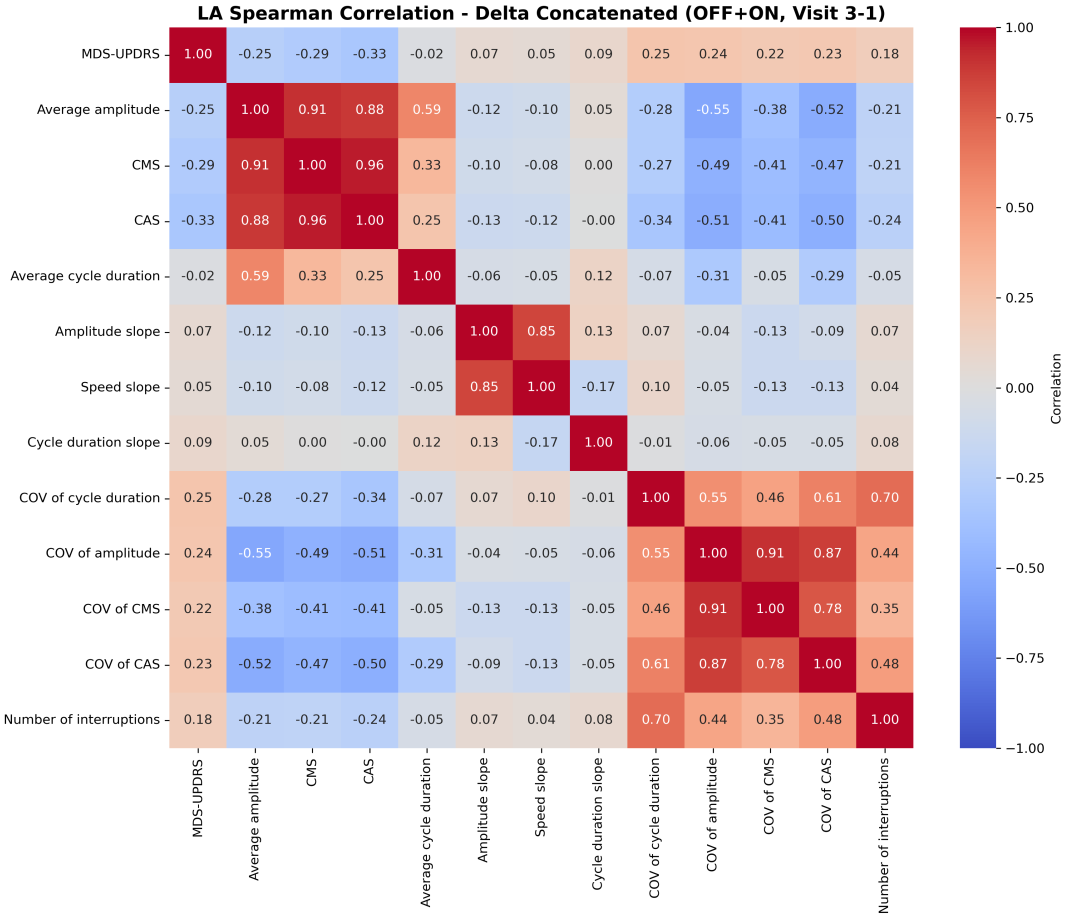


Figure S6: **Spearman correlations between longitudinal changes in leg-agility measures.** Correlation matrix of changes in video-derived motor measures between baseline and two-year follow-up.

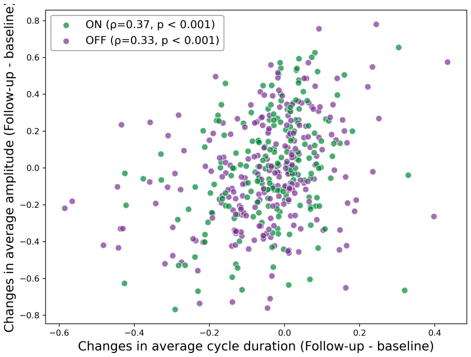


FT: Baseline to 1-year

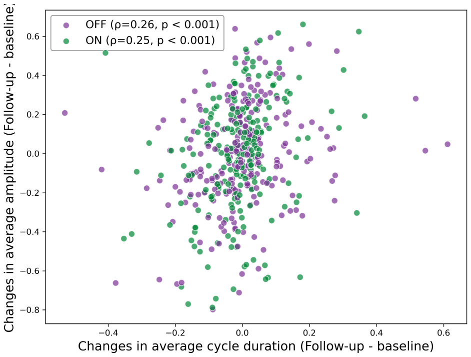


FT: Year 1 to year 2

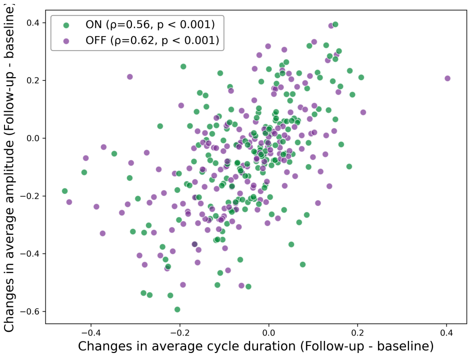


LA: Baseline to 1-year

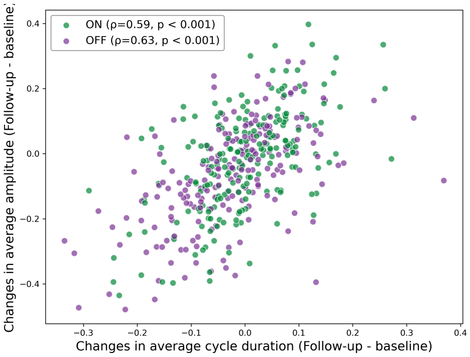


LA: Year 1 to year 2

Figure S7: **Relationship between longitudinal changes in average cycle duration and movement amplitude.** Scatterplots show changes between baseline and year 1 (left column) and between year 1 and year 2 (right column), for finger tapping (top row) and leg agility (bottom row).

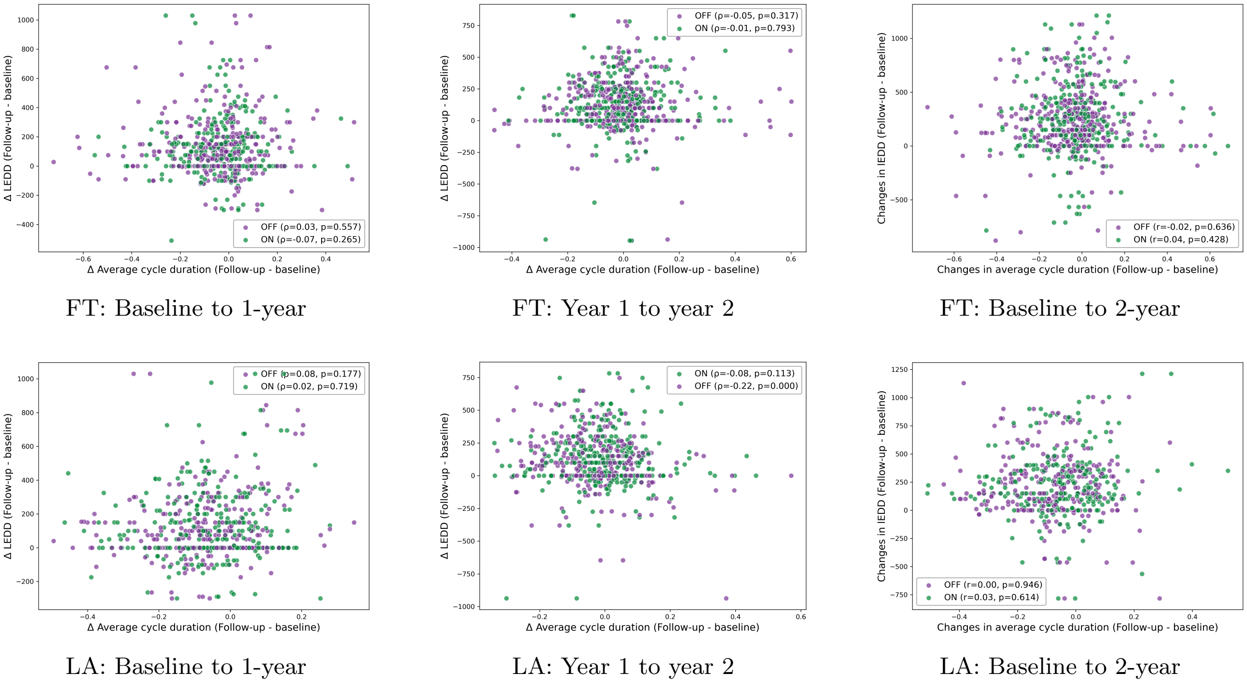


Figure S8: Relationship between changes in levodopa equivalent daily dose (LEDD) and changes in average cycle duration for finger tapping (top row) and leg agility (bottom row) across baseline to year 1, year 1 to year 2, and baseline to year 2. Each point represents an individual observation. No clear association was observed between changes in LEDD and changes in cycle duration.

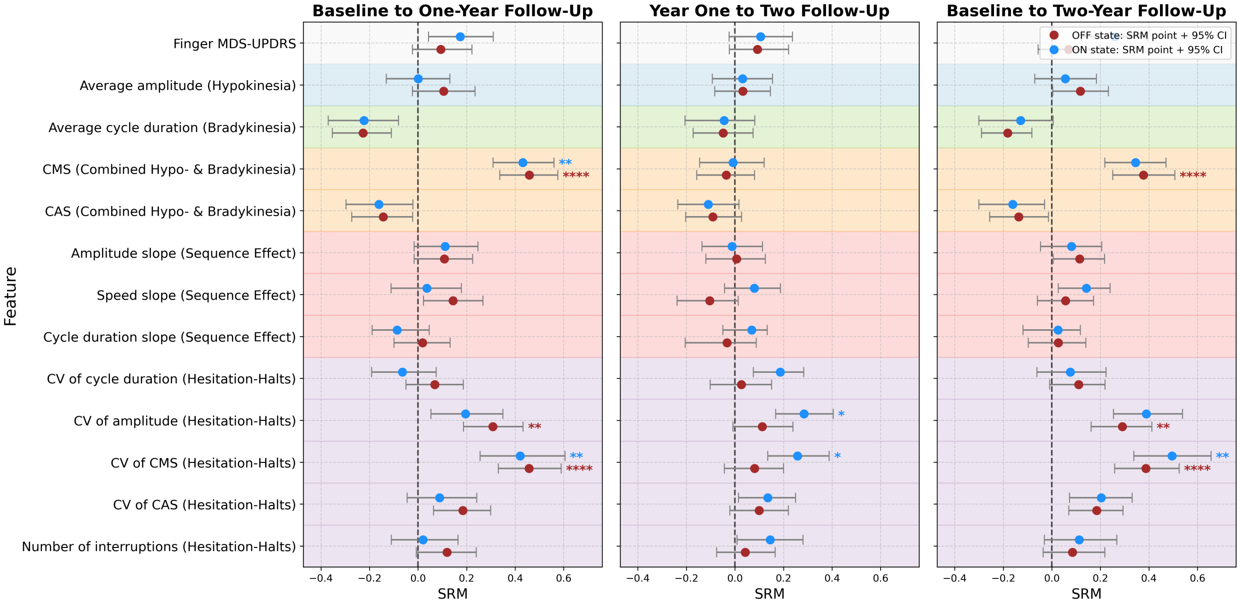


(a) Finger tapping

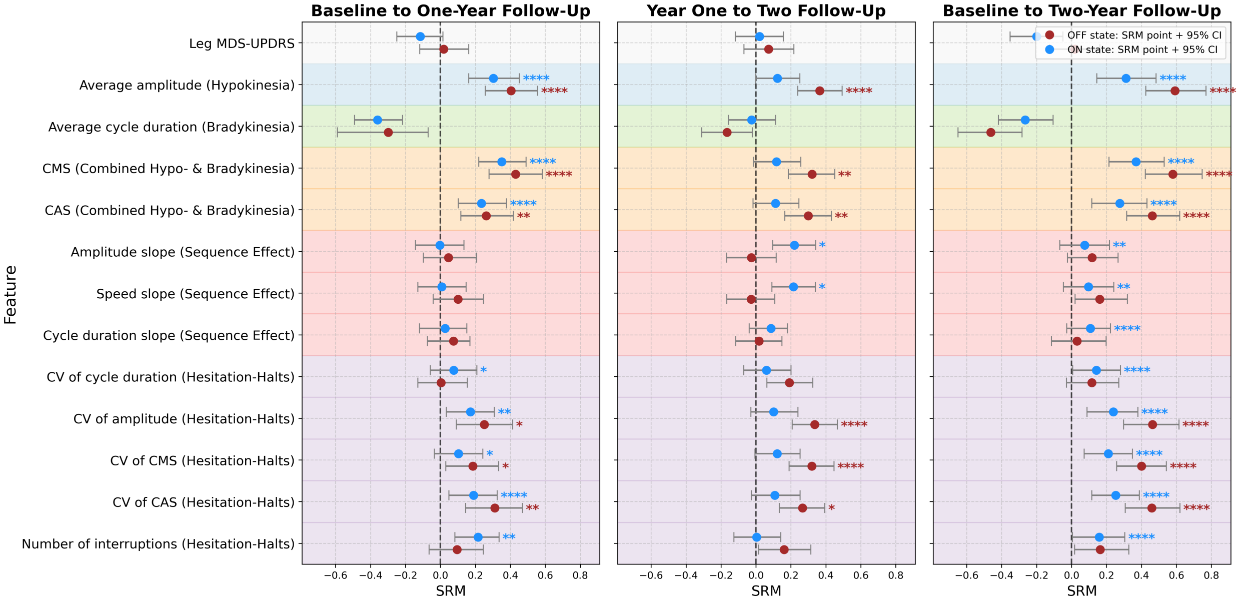


(b) Leg agility

Figure S9: **Sensitivity to disease progression quantified using the standardized response mean (SRM).** Longitudinal changes across the three follow-up intervals for finger tapping (top) and leg agility (bottom), separately for the OFF- and ON-medication states. SRM was calculated as the mean within-participant change divided by the standard deviation of individual changes ($\mathrm{SRM} = \overline{\Delta Y} / \mathrm{SD}(\Delta Y)$). Points represent SRM estimates and error bars indicate 95% confidence intervals. For ease of interpretation, effect directions were aligned such that positive longitudinal effects represented worsening. Asterisks indicate one-sided bootstrap comparisons of each video-derived measure's SRM with the corresponding MDS-UPDRS SRM within the same medication state and follow-up interval (*$p < 0.05$, **$p < 0.01$, ***$p < 0.001$, ****$p < 0.0001$).

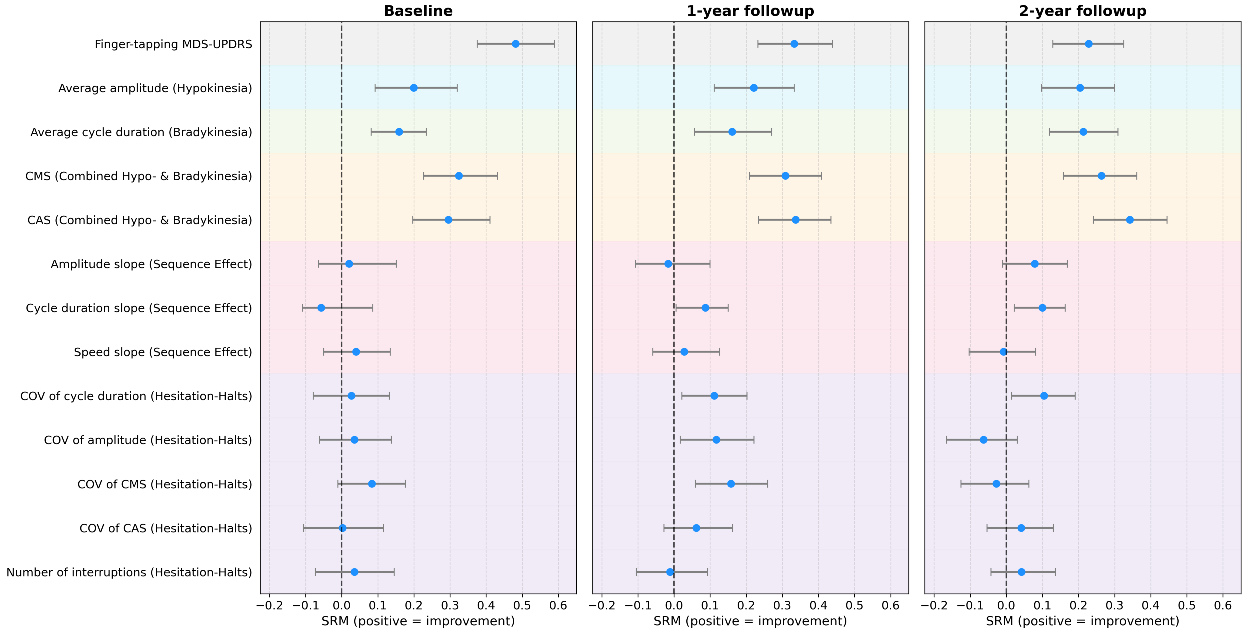



(a) Finger tapping

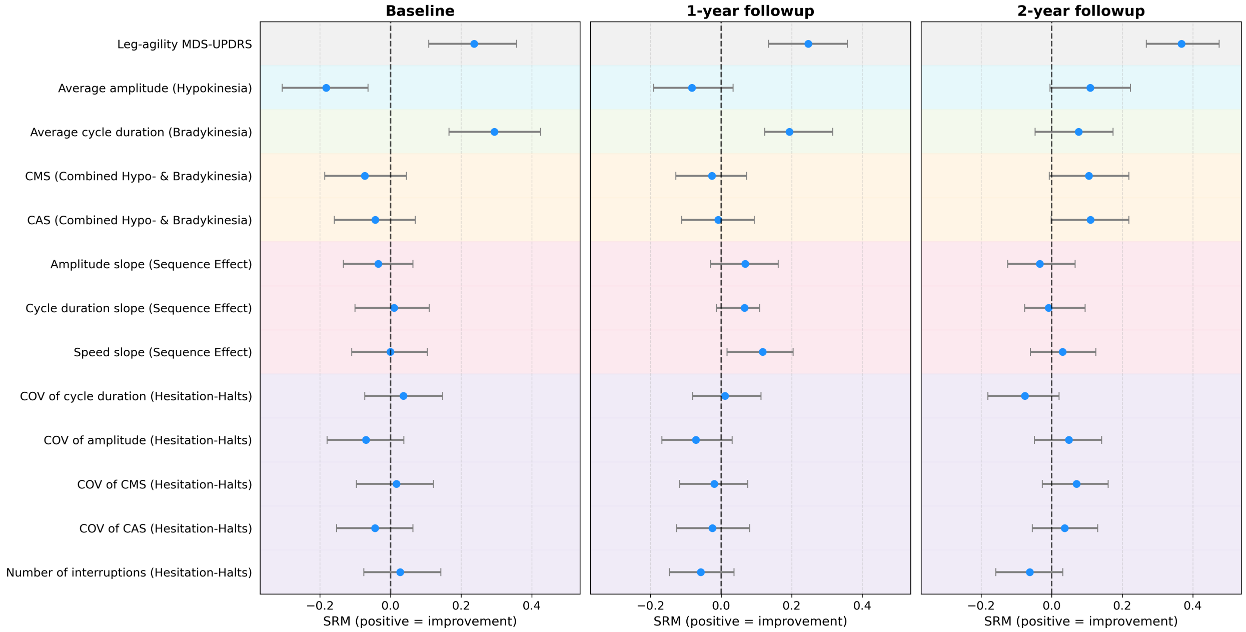



(b) Leg agility

Figure S10: **Sensitivity to dopaminergic medication across annual visits,** Finger tapping (top) and leg agility (bottom), quantified using the standardized response mean (SRM; mean within-participant ON–OFF change divided by the standard deviation of within-participant changes, $\mathrm{SRM} = \overline{\Delta Y} / \mathrm{SD}(\Delta Y)$). Points represent SRM estimates, and horizontal error bars indicate 95% confidence intervals. For ease of interpretation, effect directions were aligned such that positive medication effects represented improvement. CAS, cycle-average speed; CMS, cycle-maximum speed; CV, coefficient of variation.

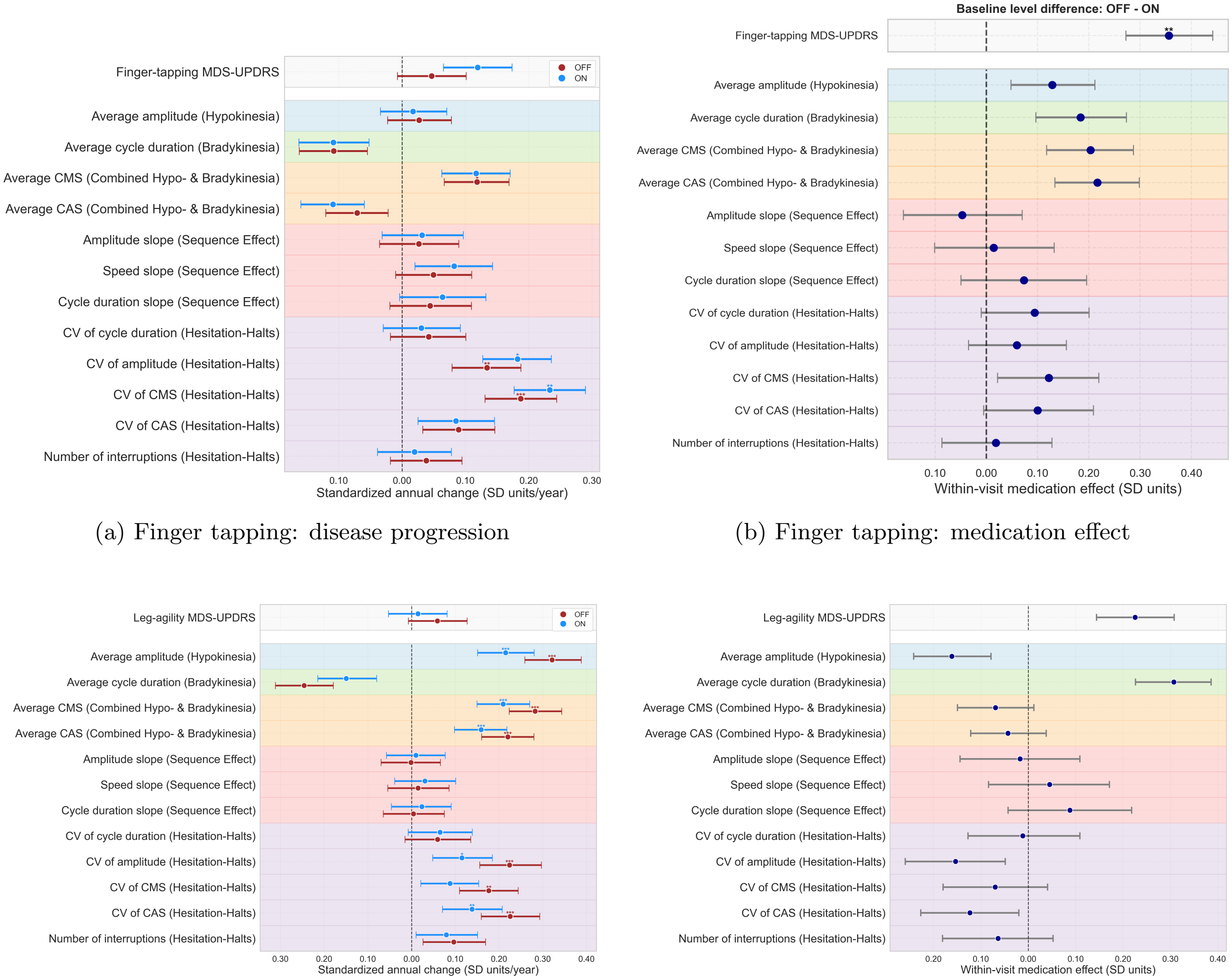


(a) Finger tapping: disease progression

(b) Finger tapping: medication effect

(c) Leg agility: disease progression

(d) Leg agility: medication effect

Figure S11: **Sensitivity analysis of disease progression and dopaminergic medication effects using a reduced minimum video duration of 8 seconds.** Standardized effects for finger tapping (top row) and leg agility (bottom row) after reducing the minimum eligible recording duration from 10 to 8 seconds. The left column shows annual progression slopes (SD units/year) for the most affected side in the OFF- and ON-medication states. The right column shows dopaminergic medication effects, representing the within-visit ON–OFF difference at baseline for the most affected side. Points represent posterior estimates, and horizontal error bars indicate 95% credible intervals. Red and blue indicate the OFF- and ON-medication states, respectively, in the progression plots. Red and blue asterisks (*, **, ***) indicate Bayesian evidence that video-derived measures exhibit larger standardized progression effects than the corresponding MDS-UPDRS ratings in the OFF- and ON-medication states, respectively. Black asterisks, where present, indicate evidence that the MDS-UPDRS rating exhibits a larger standardized medication effect than the most sensitive video-derived measure. Asterisks are based on one-sided posterior probabilities ($* > 0.95$, $** > 0.99$, $*** > 0.999$). For ease of interpretation, effect directions were aligned such that positive longitudinal effects represented worsening and positive medication effects represented improvement. CAS, cycle-average speed; CMS, cycle-maximum speed; CV, coefficient of variation.
